# Respondent-reported cause of death compared with verbal autopsy in a conflict-affected setting, Ituri, Democratic Republic of the Congo: a validation study

**DOI:** 10.64898/2026.12.03.26369569

**Authors:** Jonathan Polonsky, Lise Grout, Mouhamed Abdou Salam Mbengue, Herman Jakisa Uluba, Andrea Incerti, Iza Ciglenecki, Etienne Gignoux

**Affiliations:** Epicentre, Paris, France; Geneva Centre of Humanitarian Studies, University of Geneva, Geneva, Switzerland; Médecins Sans Frontières, Operational Centre Geneva, Geneva, Switzerland; Ministry of Health, Bunia, Democratic Republic of the Congo

**Keywords:** verbal autopsy, cause of death, mortality survey, humanitarian emergency, internally displaced persons, malaria, validation study, Democratic Republic of the Congo

## Abstract

**Introduction:** Retrospective mortality surveys in humanitarian settings commonly ask a household respondent to choose each death’s cause from a short list, and the resulting proportions inform priorities. Verbal autopsy (VA), a structured interview on the signs and symptoms preceding death, is the standard method for assigning causes where deaths are not medically certified. To our knowledge, no study has compared the survey answer with VA for the same deaths.

**Methods:** In a retrospective mortality survey in conflict-affected Angumu health zone, Democratic Republic of the Congo (March–April 2022), respondents selected each death’s cause from 11 categories. In October–December 2022, households were revisited for a VA interview, coded by clinicians (reference standard). The primary outcome was agreement and kappa between respondent-reported and clinician-coded causes, by age. The coverage gap was the proportion of clinician-coded causes with no survey category.

**Results:** Among 264 deaths with both causes (median delay from death to VA 15.3 months), agreement was 47.7% (95% CI 36.8–58.1; kappa 0.20) under 5 years and 29.2% (22.9–35.8; kappa 0.16) at 5 years and older. The coverage gap was 9.3% under 5 years and 49.4% at 5 years and older. At that age, causes without a category were mainly non-communicable diseases and HIV. Respondents reported combined malaria/anaemia more often than clinicians coded malaria or anaemia (under 5 years, 62.8% vs 45.3%, difference 17.4 percentage points, 95% CI 3.6–30.6; 5 years and older, 51.1% vs 10.7%, 40.4, 32.8–48.1). At 5 years and older, the respondents’ cause distribution was no closer to clinician coding than random allocation.

**Conclusion:** Respondent-reported causes agreed with clinician-coded VA for a minority of deaths. At 5 years and older, half of causes had no survey category, and the leading causes of death differed by method. Where causes of death inform decisions, mortality surveys should include clinician-coded VA, preferably within a year of death.

**Key questions:** *What is already known on this topic:*

- Retrospective mortality surveys in humanitarian settings routinely ask a household respondent to choose each death’s cause from a short list, and the resulting proportions are used to set priorities and evaluate interventions.
- Where an informant’s opinion of the cause was recorded during a verbal autopsy (VA) interview, it agreed with the VA-derived cause only to a limited extent.

*What this study adds:*

- In eastern DRC, the cause reported by households agreed with clinician-coded VA for fewer than half of deaths under 5 years and fewer than a third at 5 years and older.
- At 5 years and older, approximately half of deaths had a cause the survey list could not record, mainly non-communicable diseases (digestive or liver disease, cancer, heart disease or stroke) and HIV; respondents reported combined malaria/anaemia for nearly five times as many deaths as clinicians attributed to malaria or anaemia, and the resulting cause profile was no closer to clinician coding than random allocation.
- On a list extended with HIV/TB and non-communicable categories, InterVA-5 and InSilicoVA agreed with clinician coding for 41–46% of deaths at 5 years and older, compared with 18% for respondents.

*How this study might affect research, practice or policy:*

- Cause-specific proportions from the short-list question should not be reported for deaths at 5 years and older, and in settings with high malaria transmission, malaria mortality estimated from the combined malaria/anaemia response is likely to be greatly overstated at these ages.
- Evaluations of malaria interventions that use survey-reported malaria/anaemia deaths as an outcome should validate them against VA before drawing conclusions.
- Guidance for humanitarian mortality surveys should recommend clinician-coded VA within a year of death wherever causes of death inform decisions, and any short list should add HIV/TB and the main non-communicable causes (digestive or liver disease, cancer, heart disease or stroke), separate malaria from anaemia, and be tested against VA before use.

## Introduction

Retrospective mortality surveys in humanitarian settings commonly ask household respondents for the cause of each death and record it in one of a set of broad categories [1–4]. The process is rapid and requires no clinical expertise, but the broad categories limit the detail available for interpreting the mortality profile and planning a response. The Standardized Monitoring and Assessment of Relief and Transitions Methodology Manual treats cause of death as optional [5], and the Working Group for Mortality Estimation in Emergencies named cause-of-death ascertainment as a problem area in emergency mortality assessment [6].

Verbal autopsy (VA) is a standardised structured interview with a caregiver or other informed respondent after a death, from which clinicians or probabilistic algorithms assign a probable cause [7–9]. In humanitarian crises, VA has been used to assign causes of death where no registration system exists, including among displaced populations [10–12]. Where an informant’s or family’s own opinion of the cause was recorded during the VA interview or at burial registration, it agreed with the VA-derived cause to a limited extent that varied by cause [13–15]. To our knowledge, no study has compared, for the same deaths, the cause recorded by the cause-of-death question of a retrospective mortality survey with the cause assigned through VA.

Since late 2017, violence within Ituri province, Democratic Republic of the Congo (DRC), has created mass displacement of populations into and within Angumu health zone [16]. Médecins Sans Frontières (MSF) Operational Centre Geneva has supported health services in the area since 2019. Malaria transmission in the health zone is holoendemic. MSF surveys of displaced and resident populations in 2019 and 2020 reported crude and infant mortality above emergency thresholds, with malaria the main reported cause of death [16–18]. From September 2020 to January 2021, MSF and health authorities conducted three rounds of malaria mass drug administration (MDA) in four high-incidence health areas [16]. In a survey conducted in Angumu in March 2021 to evaluate the MDA, household respondents choosing from a similar list of causes attributed 66.0% of deaths of children under 5 years in villages, and 72.3% in camps for internally displaced people, to malaria or anaemia [16].

Angumu health zone comprises 22 health areas, eight of which are inaccessible due to insecurity. In March–April 2022, a baseline mortality survey was conducted in the 14 remaining health areas. It was designed to evaluate the MDA approximately one year after its last round and to provide baseline measures for further malaria interventions planned for 2022 [19]. Its outcomes included malaria-specific mortality, based on the reported cause of death. For each death in the recall period, the household respondent selected one cause from 11 broad categories, one of which combined malaria and anaemia.

The list named nine specific causes, alongside Other and Does not know. A death from any other cause could be reported as Other or under a named category. A death preceded by fever may have been reported as malaria/anaemia: presumptive treatment of fever as malaria was long the recommended policy [20], and facility studies have documented frequent overdiagnosis of malaria where laboratory confirmation is unavailable [21,22]. A 2024 serosurvey in Angumu found frequent typhoidal Salmonella infection at every age, although no case had been confirmed by culture [23]. Where respondents chose a named category for such deaths, causes without a category would be missing from the survey’s cause profile, and the malaria/anaemia share of reported deaths would exceed the proportion of deaths due to malaria or anaemia.

Because reported mortality in the baseline survey was unexpectedly high in the health areas that had received MDA, particularly Lanyi and Ugodu-Zii, we revisited the households that had reported deaths during the baseline recall period from October to December 2022, to validate each death and to conduct a VA interview. We aimed to assess:

1. how well the respondent-reported cause agreed with the clinician-coded VA cause for the same deaths on the survey’s 11 categories, among children under 5 years and people aged 5 years and older, and what proportion of clinician-coded causes had no specific category on the list;
2. how the causes assigned by two automated algorithms, InterVA-5 and InSilicoVA, compared with clinician coding; and
3. what proportion of traced reported deaths were validated at the follow-up visit.

## Methods

### Study design and setting

This validation study was nested in a retrospective mortality survey, with VA at follow-up. Baseline interviews were conducted from 31 March to 24 April 2022; follow-up visits with VA to households that had reported a death in the baseline survey were conducted from 21 October to 7 December 2022. Both visits covered the 14 accessible health areas. The baseline survey used cluster sampling based on a geographic information system [19]. Eligible deaths were of liveborn household members who died between 1 January 2021 and the household’s baseline interview date.

Analyses were unweighted, because they compared methods on the same reported deaths and did not estimate population cause fractions. Reporting follows STROBE [24] and, for agreement, GRRAS [25].

### Participants and death validation

We attempted to revisit every household that had reported a death in the baseline survey. At the follow-up visit, surveyors first administered a shortened baseline questionnaire. With it, they confirmed the death, the deceased’s household membership, and the date of death within the recall period (definitions in the Supplementary Methods). Validation status was derived for each death from the follow-up records: deaths failing any check were invalidated and the rest validated. Surveyors also asked the cause of death again (the re-asked cause), before the VA interview. Whether the same household member answered at both visits was not recorded.

### Verbal-autopsy interviews and record linkage

Four surveyors from the baseline team, without medical training, conducted the VA interviews in Alur or Kiswahili with the WHO 2022 instrument in KoboCollect, after training and piloting [7]. The open narrative was audio-recorded, transcribed, and translated into French.

VA records were linked to reported deaths primarily through a look-up table compiled by hand, and otherwise by reviewed record matching on household, name, sex, age and date of death (Supplementary Methods). The analytic cohort comprised VA records of liveborn deaths linked to a reported death, whatever its validation status; VA-recorded stillbirths, second interviews, and unlinked VA records were excluded. Validated deaths without a linked VA record were classed as lost to follow-up.

### Respondent-reported and clinician-coded causes

In the baseline mortality survey, household respondents chose one cause for each death from 11 broad categories: Malaria/anaemia, Cough/respiratory, Diarrhoea/vomiting, Measles, Malnutrition, Oedema, Accident, Violence, Complications during delivery, Other, and Does not know. Respondents who chose Other could specify the cause in free text.

Seven MSF medical doctors, trained online, reviewed the completed VA questionnaires and translated narratives, blinded to the respondent-reported cause. Each assigned one underlying cause, or “undetermined”, using the International Classification of Diseases, 10th revision (ICD-10) [26] and its Start-up Mortality List (ICD-10-SMoL) version 2.1 [27]. Clinician coding, which used the full interview and narrative, was the reference standard for every comparison.

Most records were coded by one clinician. Records from Lanyi and Ugodu-Zii were to be coded twice, by a doctor at the Angumu health-zone hospital and by an MSF or Epicentre clinician, and further records were added for reasons not recorded. The double-coded records therefore form a purposive, non-random subset. Discordant codes were reconciled at meetings into one final cause, except in 3 double-coded records that had no recorded final cause. These records were treated as having no clinician-coded cause and were excluded from every comparison with clinician coding.

### Computer-coded causes

InterVA-5 version 1.1.3 [28,29] and InSilicoVA version 1.4.2 [30] were run through openVA version 1.2.0 [31]. We ran InterVA-5 with the high HIV setting, the package default, which fixes the prior proportion of HIV/AIDS-related deaths at 0.05. We used its high malaria setting to reflect holoendemic transmission. We used the top cause from each algorithm.

### Mapping of causes to the survey categories

We mapped each clinician-coded and algorithm cause to the survey category a respondent would have needed to choose (full map in Supplementary Table S2). Clinician “undetermined” was mapped to Does not know, and causes without a survey category to Other.

An extended list added HIV/TB and Non-communicable to the 11 categories, formed from causes otherwise mapped to Other, with tuberculosis moved to HIV/TB. These two groups held most clinician-coded causes without a survey category, and were chosen after the 11-category results were known (Supplementary Table S2). The algorithms were compared on the extended list without Oedema (12 categories), because no algorithm cause maps to Oedema.

### Outcomes and statistical analysis

The paired cohort comprised analytic-cohort deaths with both a respondent-reported and a clinician-coded cause. The primary outcome was individual agreement and Cohen’s kappa between respondent-reported and clinician-coded causes on the 11 survey categories, by age at death: under 5 years and 5 years and older. Agreement was the number of deaths assigned the same category by both sources divided by the number of paired deaths, and kappa corrected it for chance. Kappa, which depends on the prevalence of each category in both sources, is reported beside agreement. Deaths placed in Other by both sources counted as agreeing, although their underlying causes may differ.

The coverage gap was the proportion of paired deaths whose clinician-coded cause was mapped to Other. Agreement was also calculated in the specific-category subset, the deaths whose clinician-coded cause was neither Other nor Does not know. No kappa was calculated in this subset, which is defined by the reference standard’s own answer. To measure how far agreement depended on Other, we calculated agreement on the extended list.

To show where disagreement arose, we calculated per-category sensitivity and positive predictive value (PPV). Sensitivity was the number of deaths assigned a category by both sources divided by the number in that clinician-coded category, and PPV the same number divided by the number in that respondent-reported category.

We examined the malaria/anaemia category further, because malaria was the target of the MDA and of the 2022 interventions, and malaria/anaemia was the most frequent response in previous surveys in Angumu [16]. The malaria/anaemia paired difference was the proportion of paired deaths with the combined malaria/anaemia response minus the proportion with a clinician-coded cause of malaria or anaemia. Clinician “undetermined” counted as neither. Combined responses were classified by clinician-coded cause as malaria, anaemia, or another cause.

To assess the stability of the respondent-reported cause between visits, we calculated agreement and kappa between the baseline and re-asked answers for paired deaths with a re-asked cause. To assess whether the re-asked cause agreed more closely with clinician coding, we calculated the paired difference in agreement (re-asked minus baseline answer), overall and in the specific-category subset.

Cause-specific mortality fractions (CSMFs) were the proportions of deaths assigned to each category. To compare cause distributions, CSMF accuracy was calculated on a scale from 0 to 1 [32]. For chance correction, the benchmark was the expected CSMF accuracy of allocating the same deaths at random to the 11 or 12 categories, which adapts the random-allocation correction [33] to the observed deaths and clinician-coded distribution. A chance-corrected value whose interval included 0 was not distinguishable from random allocation.

The algorithm cohort comprised paired deaths with a top cause from both algorithms. In it, InterVA-5, InSilicoVA, and the respondent-reported cause were each compared with clinician coding on the extended list without Oedema by age, and the two algorithms with each other. To compare them where respondents had a category available, the three were also compared on the 11 categories in the specific-category subset. To describe the reliability of the reference standard, we compared the two clinicians’ causes for double-coded records on the 11 categories, the extended list, and the exact ICD-10-SMoL cause. For the third aim, we calculated the proportion of traced deaths that were validated.

Six sensitivity analyses (Supplementary Methods) assessed whether the findings depended on the map of causes to categories, on the assumption that combined responses meant malaria, on clinician sensitivity for malaria, and on the InterVA-5 HIV setting.

Intervals are 95% household-clustered percentile bootstrap intervals (10,000 resamples). Analyses were complete-case. Agreement was also calculated by sex, following the SAGER guidelines [34] (Supplementary Table S12). Analyses used R version 4.5.2 [35].

### Ethical approval

The MSF Ethics Review Board and the Ethics Committee of the University of Kisangani approved the protocol and the amendment for the follow-up visits. Oral consent was obtained for death validation and written consent for VA, with an independent witness for participants unable to read. The study followed the Declaration of Helsinki.

### Patient and public involvement

Village chiefs were informed of the study and their approval was sought. Patients and the public were not involved in the design, conduct, or reporting of the study.

## Results

### Participants and death validation

Of 438 deaths reported in 384 households, 388 (88.6%) were traced. The other 50 (11.4%) were untraceable (Figure 1; Supplementary Table S1). Of the traced deaths, 293 (75.5%) were validated and 95 (24.5%) were invalidated. The status was based on a death listed again at the follow-up visit for 253 deaths, a linked VA record alone for 30, and the field log alone for 31. The visits also listed 31 further deaths in the recall period that were not matched to a reported death; some of these may have been omitted at baseline.

**Figure 1.**
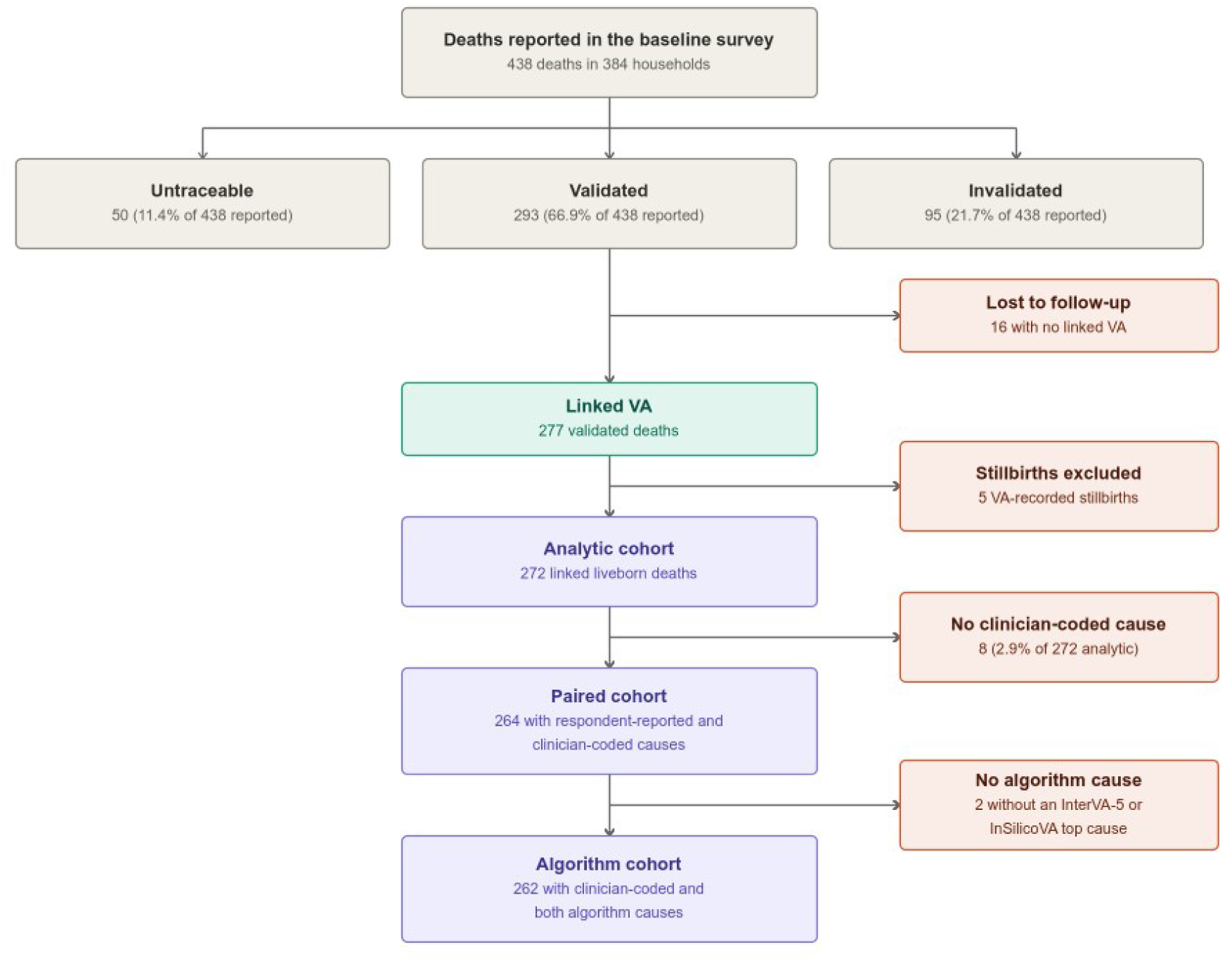
Flow of deaths reported at baseline by validation status and verbal autopsy linkage into the analytic, paired, and algorithm cohorts, Angumu health zone, Democratic Republic of the Congo, 2022. VA, verbal autopsy. Validation status was derived for each death from the follow-up visit (Supplementary Table S1); percentages are of the 438 reported deaths. A death with a linked VA record enters the analytic cohort whatever its validation status; lost to follow-up are the 16 validated deaths with no linked VA record. VA records not linked to a reported death are in Supplementary Table S1c.

VA records were linked to 277 reported deaths, all of them validated, and the other 16 validated deaths (5.5%) were lost to follow-up (Supplementary Table S3). After 5 linked stillbirths were excluded, the analytic cohort comprised 272 deaths. Of these, 264 had a clinician-coded cause and formed the paired cohort, 86 under 5 years and 178 aged 5 years and older. Of the 264, 262 had a top cause from both algorithms (the algorithm cohort).

Males and deaths at 5 years and older made up 65.8% and 68.0% of the 272 deaths in the analytic cohort, compared with 61.6% and 66.9% of the 438 reported deaths (Table 1). The median interval from death to VA interview was 15.3 months (interquartile range 11.7–18.7).

**Table 1.** Characteristics of the analytic cohort and of all deaths reported in the baseline mortality survey, Angumu health zone, 2022.

| **Characteristic** | **Analytic cohort (n=272)** | **Deaths reported in the baseline mortality survey (n=438)** |
|---|---|---|
| Male sex, n (%) | 179 (65.8) | 270 (61.6) |
| Aged 5 years and older, n (%) | 185 (68.0) | 293 (66.9) |
| VA age group, n (%) |  |  |
| Neonate (under 28 days) | 25 (9.2) |  |
| Child (4 weeks to 11 years) | 83 (30.5) |  |
| Adult (12 years and older) | 164 (60.3) |  |
| Health area, n (%) |  |  |
| Abia | 19 (7.0) | 29 (6.6) |
| Anzika | 7 (2.6) | 18 (4.1) |
| Apala | 15 (5.5) | 23 (5.3) |
| Ara | 12 (4.4) | 13 (3.0) |
| Awasi | 9 (3.3) | 17 (3.9) |
| Cawa | 17 (6.2) | 23 (5.3) |
| Gengere | 11 (4.0) | 23 (5.3) |
| Lanyi | 48 (17.6) | 85 (19.4) |
| Linga | 24 (8.8) | 24 (5.5) |
| Pakala | 3 (1.1) | 25 (5.7) |
| Panyandong | 18 (6.6) | 24 (5.5) |
| UA | 15 (5.5) | 17 (3.9) |
| Ugodu-Zii | 48 (17.6) | 77 (17.6) |
| Uyandu | 26 (9.6) | 40 (9.1) |
| Death-to-VA interval, median months (IQR) | 15.3 (11.7–18.7) | Not applicable |

VA, verbal autopsy; IQR, interquartile range. The analytic cohort is the linked VA records of liveborn deaths. VA age groups follow the module of the WHO 2022 VA instrument administered. The death-to-VA interval runs from the VA date of death to the interview date (the date recorded on the VA form, or otherwise the date the form was opened) and applies to VA records only. Percentages use the column total.

### Reliability of clinician coding

The two clinicians assigned the same survey category to 58 of the 89 double-coded records (65.2%, 95% CI 54.1–75.0), with a kappa of 0.56 (95% CI 0.42–0.69) (Supplementary Table S7). They assigned the same ICD-10-SMoL cause to 40 records (44.9%, 95% CI 33.7–55.7; kappa 0.42, 95% CI 0.31–0.53). The first coder rated certainty as low for 37 double-coded records (41.6%), compared with 50 of the 174 single-coded records (28.7%).

### Agreement between respondent-reported and clinician-coded causes

The respondent-reported cause agreed with the clinician-coded cause for 35.2% (95% CI 29.4–41.2) of the 264 paired deaths (kappa 0.20, 95% CI 0.14–0.27) (Table 2; Figure 2). Under 5 years, agreement was 47.7% (95% CI 36.8–58.1; kappa 0.20, 95% CI 0.06–0.34). At 5 years and older, it was 29.2% (95% CI 22.9–35.8; kappa 0.16, 95% CI 0.10–0.23). Both sources placed 18 deaths (6.8%) in Other, all aged 5 years and older.

**Figure 2.**
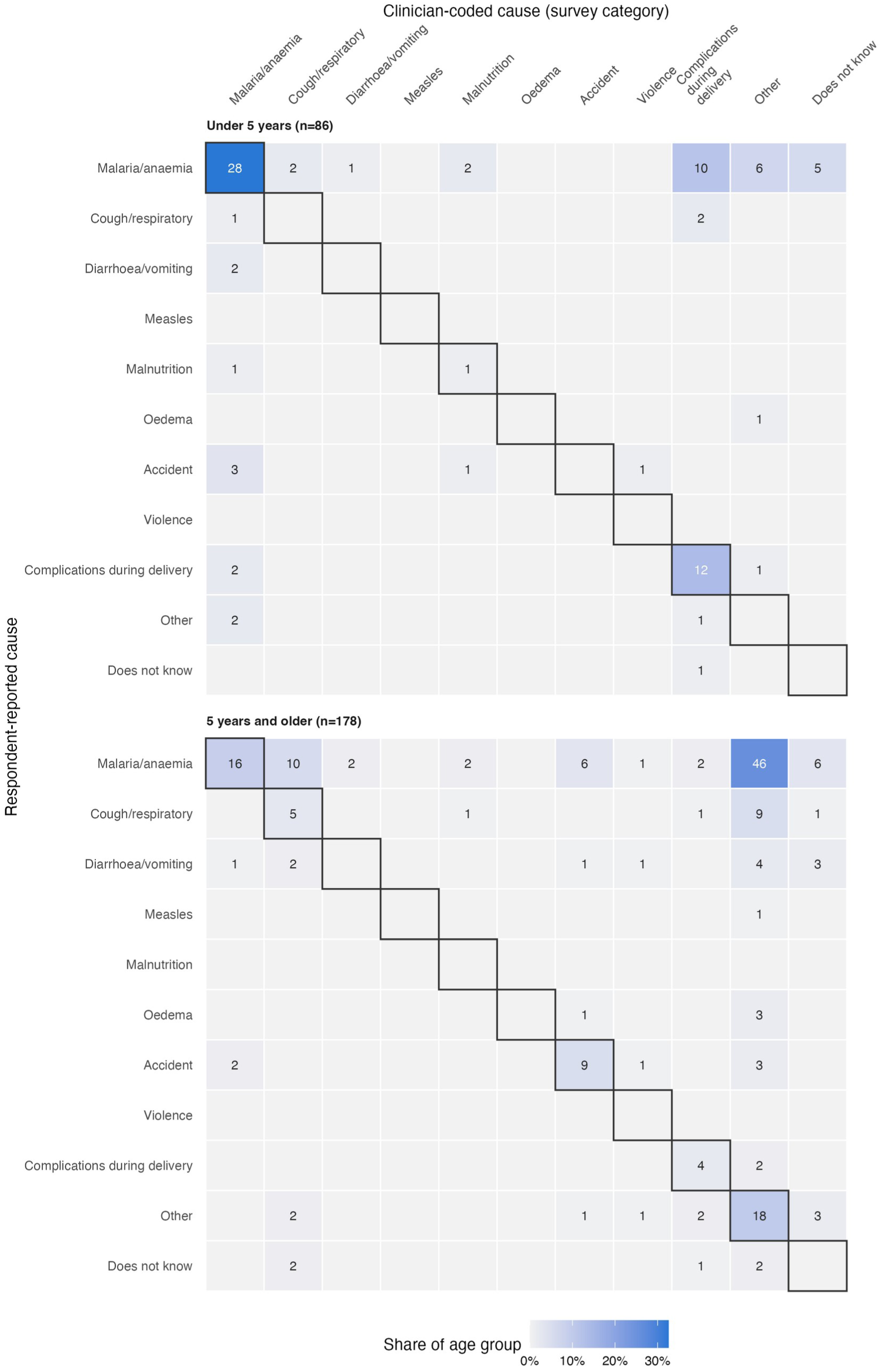
Respondent-reported category against clinician-coded cause mapped to the 11 survey categories, by age, 264 paired deaths, Angumu health zone, 2022.

**Table 2.** Agreement between respondent-reported and clinician-coded causes, category distributions, malaria/anaemia paired difference, and re-asked cause, by age, 264 paired deaths, Angumu health zone, 2022.

| ***A*** |  |  |  |  |  |  |
| **Metric** | **All ages (n=264)** | **Under 5 years (n=86)** | **5 years and older (n=178)** |  |  |  |
|---|---|---|---|---|---|---|
| Individual agreement, % (95% CI) | 35.2 (29.4–41.2) | 47.7 (36.8–58.1) | 29.2 (22.9–35.8) |  |  |  |
| Cohen’s kappa (95% CI) | 0.20 (0.14–0.27) | 0.20 (0.06–0.34) | 0.16 (0.10–0.23) |  |  |  |
| Both coded Other (counted as agreement), % (95% CI) | 6.8 (3.9–10.0) | 0.0 (0.0–0.0) | 10.1 (5.8–14.8) |  |  |  |
| Clinician-coded cause in Other (coverage gap), % (95% CI) | 36.4 (30.6–42.2) | 9.3 (3.5–15.7) | 49.4 (42.2–56.5) |  |  |  |
| Individual agreement where the clinician-coded cause has a specific survey category, % (95% CI) | 50.0 (41.9–57.7); n=150 | 56.2 (44.3–67.1); n=73 | 44.2 (33.8–55.8); n=77 |  |  |  |
| Extended list: individual agreement, % (95% CI) | 27.7 (22.3–33.2) | 47.7 (36.8–58.1) | 18.0 (12.6–23.6) |  |  |  |
| Extended list: Cohen’s kappa (95% CI) | 0.15 (0.10–0.20) | 0.20 (0.06–0.34) | 0.10 (0.06–0.15) |  |  |  |
| Extended list: clinician-coded cause in residual Other, % (95% CI) | 6.4 (3.7–9.5) | 4.7 (1.1–9.4) | 7.3 (3.8–11.4) |  |  |  |
| ***B*** |  |  |  |  |  |  |
| **Metric** | **All ages** | **Under 5 years** | **5 years and older** |  |  |  |
| Re-asked cause, individual agreement, % (95% CI), all paired deaths with a re-asked cause | 56.5 (49.7–63.3); 113/200 | 66.1 (53.3–78.0); 41/62 | 52.2 (44.0–60.3); 72/138 |  |  |  |
| Baseline answer, same deaths, individual agreement, % (95% CI), all paired deaths with a re-asked cause | 35.0 (28.2–41.7); 70/200 | 48.4 (35.6–60.9); 30/62 | 29.0 (21.7–36.7); 40/138 |  |  |  |
| Difference, re-asked minus baseline, individual agreement, % (95% CI), all paired deaths with a re-asked cause | 21.5 (13.5–29.4) pp | 17.7 (4.6–31.0) pp | 23.2 (12.9–33.3) pp |  |  |  |
| Re-asked cause, Cohen’s kappa (95% CI), all paired deaths with a re-asked cause | 0.42 (0.34–0.51) | 0.49 (0.32–0.64) | 0.34 (0.24–0.44) |  |  |  |
| Baseline answer, same deaths, Cohen’s kappa (95% CI), all paired deaths with a re-asked cause | 0.20 (0.12–0.27) | 0.22 (0.04–0.39) | 0.16 (0.08–0.23) |  |  |  |
| Difference, re-asked minus baseline, Cohen’s kappa (95% CI), all paired deaths with a re-asked cause | 0.23 (0.13–0.32) | 0.26 (0.08–0.46) | 0.18 (0.06–0.30) |  |  |  |
| Re-asked cause, individual agreement, % (95% CI), clinician-coded cause has a specific category | 61.4 (51.8–70.3); 70/114 | 78.4 (65.3–90.0); 40/51 | 47.6 (34.9–60.3); 30/63 |  |  |  |
| Baseline answer, same deaths, individual agreement, % (95% CI), clinician-coded cause has a specific category | 49.1 (39.7–58.3); 56/114 | 58.8 (44.2–72.5); 30/51 | 41.3 (30.2–54.0); 26/63 |  |  |  |
| Difference, re-asked minus baseline, individual agreement, % (95% CI), clinician-coded cause has a specific category | 12.3 (0.9–23.0) pp | 19.6 (3.8–34.7) pp | 6.3 (−9.5 to 20.6) pp |  |  |  |
| ***C*** |  |  |  |  |  |  |
| **Survey category** | **All ages (n=264): Respondent-reported, n (%)** | **All ages (n=264): Clinician coding, n (%)** | **Under 5 years (n=86): Respondent-reported, n (%)** | **Under 5 years (n=86): Clinician coding, n (%)** | **5 years and older (n=178): Respondent-reported, n (%)** | **5 years and older (n=178): Clinician coding, n (%)** |
| Malaria/anaemia | 145 (54.9) | 58 (22.0) | 54 (62.8) | 39 (45.3) | 91 (51.1) | 19 (10.7) |
| Cough/respiratory | 20 (7.6) | 23 (8.7) | 3 (3.5) | 2 (2.3) | 17 (9.6) | 21 (11.8) |
| Diarrhoea/vomiting | 14 (5.3) | 3 (1.1) | 2 (2.3) | 1 (1.2) | 12 (6.7) | 2 (1.1) |
| Measles | 1 (0.4) | 0 (0.0) | 0 (0.0) | 0 (0.0) | 1 (0.6) | 0 (0.0) |
| Malnutrition | 2 (0.8) | 7 (2.7) | 2 (2.3) | 4 (4.7) | 0 (0.0) | 3 (1.7) |
| Oedema | 5 (1.9) | 0 (0.0) | 1 (1.2) | 0 (0.0) | 4 (2.2) | 0 (0.0) |
| Accident | 20 (7.6) | 18 (6.8) | 5 (5.8) | 0 (0.0) | 15 (8.4) | 18 (10.1) |
| Violence | 0 (0.0) | 5 (1.9) | 0 (0.0) | 1 (1.2) | 0 (0.0) | 4 (2.2) |
| Complications during delivery | 21 (8.0) | 36 (13.6) | 15 (17.4) | 26 (30.2) | 6 (3.4) | 10 (5.6) |
| Other | 30 (11.4) | 96 (36.4) | 3 (3.5) | 8 (9.3) | 27 (15.2) | 88 (49.4) |
| Does not know | 6 (2.3) | 18 (6.8) | 1 (1.2) | 5 (5.8) | 5 (2.8) | 13 (7.3) |
| **Comparison** | **Age group** | **Paired deaths, n** | **Respondent-reported malaria/anaemia, %** | **Clinician-coded malaria or anaemia, %** | **Difference (respondent-reported minus clinician-coded), pp (95% CI)** |  |
| Malaria/anaemia (combined survey category vs clinician-coded malaria or anaemia) | All ages | 264 | 54.9 | 22.0 | 33.0 (26.1–39.9) |  |
|  | Under 5 years | 86 | 62.8 | 45.3 | 17.4 (3.6–30.6) |  |
|  | 5 years and older | 178 | 51.1 | 10.7 | 40.4 (32.8–48.1) |  |

A, agreement on the 11 survey categories (primary outcome) and on the extended list, which adds HIV/TB and Non-communicable; agreement in the specific-category subset (clinician-coded cause neither Other nor Does not know) is reported without kappa, because that subset is defined by the reference standard. B, re-asked cause at the follow-up visit and baseline answer against clinician coding in the paired deaths with a re-asked cause, with the difference (re-asked minus baseline); cells give agreeing/paired deaths. C, category distributions by source, and the malaria/anaemia paired difference (respondent-reported minus clinician-coded). Deaths placed in Other by both sources count as agreement. Clinician “undetermined” is mapped to Does not know. Sensitivity and PPV by category are in Supplementary Table S5, and CSMF accuracy in Supplementary Table S6. PPV, positive predictive value; CSMF, cause-specific mortality fraction; pp, percentage points; CI, confidence interval; 95% CIs are household-clustered percentile bootstrap intervals (10,000 resamples). Clinician coding is the reference standard.

The coverage gap was 36.4% (95% CI 30.6–42.2; 96 of 264 paired deaths): 8 of 86 (9.3%) under 5 years and 88 of 178 (49.4%) at 5 years and older. In the specific-category subset, agreement was 50.0% (95% CI 41.9–57.7; 75 of 150), 56.2% (41 of 73) under 5 years, and 44.2% (34 of 77) at 5 years and older.

Of the 96 paired deaths whose clinician-coded cause had no survey category, clinicians most often coded digestive or liver disease (23), cancer (18), a serious infection such as typhoid, septicaemia or meningitis (17), HIV disease (14), or heart disease or stroke (10); on the extended list, only the infections remained in Other. Respondent agreement on the extended list was 27.7% (95% CI 22.3–33.2; kappa 0.15, 95% CI 0.10–0.20). It was 47.7% under 5 years and 18.0% at 5 years and older.

Respondent reports of Complications during delivery and Other most often matched the clinician-coded category (PPV 76.2%, 16 of 21, and 60.0%, 18 of 30). Among categories with a reportable interval, sensitivity was lowest for Cough/respiratory (21.7%, 5 of 23) and Other (18.8%, 18 of 96) (Supplementary Table S5).

CSMF accuracy of the respondent-reported distribution under 5 years was 0.73 (95% CI 0.61–0.83), and 0.55 (95% CI 0.30–0.73) after correction for chance, above random allocation (Supplementary Table S6). At 5 years and older, it was 0.51 (95% CI 0.43–0.58), and the chance-corrected value of −0.04 (95% CI −0.21 to 0.13) was not distinguishable from random allocation.

### Malaria/anaemia

Respondents gave the combined malaria/anaemia response for 145 of the 264 paired deaths (54.9%), whereas clinicians coded malaria or anaemia for 58 (22.0%), 33.0 percentage points (pp) lower (95% CI 26.1–39.9) (Table 2). Under 5 years, the respondent-reported proportion was 62.8% and the clinician-coded proportion 45.3%, 17.4 pp lower (95% CI 3.6–30.6). At 5 years and older, they were 51.1% and 10.7%, 40.4 pp lower (95% CI 32.8–48.1).

Of the 145 combined responses, clinicians coded 41 (28.3%) as malaria, 3 (2.1%) as anaemia, and 101 (69.7%) as another cause. Of the clinician-coded malaria or anaemia deaths, respondents gave the combined response for 28 of 39 under 5 years (sensitivity 71.8%, 95% CI 56.8–85.4) and 16 of 19 at 5 years and older (84.2%). The PPV of the combined response was 51.9% (28 of 54) under 5 years and 17.6% (16 of 91) at 5 years and older. Of these 91 deaths, 46 had a clinician-coded cause mapped to Other; on the extended list, clinicians coded 34 as Non-communicable and 14 as HIV/TB (Supplementary Table S4).

In sensitivity analyses, agreement on the 11 categories ranged from 31.8% to 38.8% under three alternative maps, and the combined response exceeded clinician-coded malaria alone by 34.5 pp (95% CI 27.6–41.4) (Supplementary Results).

### Re-asked cause at the follow-up visit

Of the 264 paired deaths, 200 had a re-asked cause. The baseline and re-asked answers agreed for 81 of these deaths (40.5%, 95% CI 33.7–47.6; kappa 0.18, 95% CI 0.09–0.26). The re-asked cause was Malaria/anaemia for 39.5% of these deaths, compared with 54.5% for the baseline answer.

The re-asked cause agreed with clinician coding for 113 of the 200 deaths (56.5%, 95% CI 49.7–63.3), and the baseline answer for 70 (35.0%, 95% CI 28.2–41.7), a difference of 21.5 pp (95% CI 13.5–29.4). The difference was 17.7 pp (95% CI 4.6–31.0) under 5 years and 23.2 pp (95% CI 12.9–33.3) at 5 years and older. At 5 years and older, 28 of the 32 additional agreements were deaths placed in Other by both the re-asked cause and the clinician. In the specific-category subset, agreement with clinician coding was 19.6 pp higher with the re-asked cause under 5 years (95% CI 3.8–34.7), whereas the difference at 5 years and older was not distinguishable from zero (Table 2B).

### Computer-coded causes compared with clinician coding

In the 262 algorithm-cohort deaths, InterVA-5 and InSilicoVA assigned the same extended-list category to 66.8% (95% CI 61.1–72.3; kappa 0.61, 95% CI 0.55–0.67).

On the extended list without Oedema, InterVA-5 agreed with clinician coding for 44.7% of these deaths (95% CI 38.7–50.6; kappa 0.36, 95% CI 0.29–0.42) (Table 3). InSilicoVA agreed for 42.7% (95% CI 36.7–48.6; kappa 0.34, 95% CI 0.27–0.40), and the respondent-reported cause for 27.5% (95% CI 22.0–33.2; kappa 0.15, 95% CI 0.10–0.20). Under 5 years (84 deaths), agreement was 42.9% for InterVA-5, 46.4% for InSilicoVA, and 47.6% for the respondent-reported cause. At 5 years and older, it was 45.5%, 41.0%, and 18.0%, respectively. In the specific-category subset of the algorithm cohort (148 deaths), on the 11 categories, agreement was 50.0% for the respondent-reported cause (95% CI 42.0–58.1), 42.6% for InterVA-5 (95% CI 34.5–50.7), and 44.6% for InSilicoVA (95% CI 36.6–52.7).

**Table 3.** InterVA-5, InSilicoVA, and respondent-reported causes against clinician coding on the extended list without Oedema, by age, 262 deaths, Angumu health zone, 2022.

| ***A*** |  |  |  |  |  |  |
| **Metric** | **Age group** | **Respondent-reported cause** | **InterVA-5** | **InSilicoVA** |  |  |
|---|---|---|---|---|---|---|
| Individual agreement, % (95% CI) | All ages (n=262) | 27.5 (22.0–33.2) | 44.7 (38.7–50.6) | 42.7 (36.7–48.6) |  |  |
|  | Under 5 years (n=84) | 47.6 (36.8–58.3) | 42.9 (31.7–53.7) | 46.4 (35.4–57.3) |  |  |
|  | 5 years and older (n=178) | 18.0 (12.6–23.6) | 45.5 (38.4–52.6) | 41.0 (33.9–48.0) |  |  |
| Cohen’s kappa (95% CI) | All ages (n=262) | 0.15 (0.10–0.20) | 0.36 (0.29–0.42) | 0.34 (0.27–0.40) |  |  |
|  | Under 5 years (n=84) | 0.19 (0.05–0.33) | 0.33 (0.23–0.42) | 0.36 (0.25–0.46) |  |  |
|  | 5 years and older (n=178) | 0.10 (0.06–0.15) | 0.32 (0.24–0.41) | 0.28 (0.19–0.36) |  |  |
| CSMF accuracy (95% CI) | All ages (n=262) | 0.51 (0.44–0.57) | 0.74 (0.67–0.79) | 0.70 (0.63–0.75) |  |  |
|  | Under 5 years (n=84) | 0.73 (0.59–0.82) | 0.56 (0.43–0.65) | 0.56 (0.44–0.67) |  |  |
|  | 5 years and older (n=178) | 0.39 (0.31–0.45) | 0.81 (0.72–0.86) | 0.75 (0.66–0.81) |  |  |
| ***B*** |  |  |  |  |  |  |
| **Age group** | **Category** | **Clinician coding, n (%)** | **InterVA-5, n (%)** | **InSilicoVA, n (%)** | **InterVA-5 minus clinician coding, pp** | **InSilicoVA minus clinician coding, pp** |
| All ages (n=262) | Malaria/anaemia | 57 (21.8) | 17 (6.5) | 17 (6.5) | −15.3 | −15.3 |
|  | Cough/respiratory | 11 (4.2) | 18 (6.9) | 31 (11.8) | 2.7 | 7.6 |
|  | Diarrhoea/vomiting | 3 (1.1) | 18 (6.9) | 14 (5.3) | 5.7 | 4.2 |
|  | Measles | 0 (0.0) | 0 (0.0) | 0 (0.0) | 0.0 | 0.0 |
|  | Malnutrition | 6 (2.3) | 2 (0.8) | 4 (1.5) | −1.5 | −0.8 |
|  | Accident | 18 (6.9) | 14 (5.3) | 14 (5.3) | −1.5 | −1.5 |
|  | Violence | 5 (1.9) | 5 (1.9) | 3 (1.1) | 0.0 | −0.8 |
|  | Complications during delivery | 36 (13.7) | 31 (11.8) | 30 (11.5) | −1.9 | −2.3 |
|  | HIV/TB | 26 (9.9) | 60 (22.9) | 19 (7.3) | 13.0 | −2.7 |
|  | Non-communicable | 65 (24.8) | 76 (29.0) | 77 (29.4) | 4.2 | 4.6 |
|  | Other | 17 (6.5) | 13 (5.0) | 53 (20.2) | −1.5 | 13.7 |
|  | Does not know | 18 (6.9) | 8 (3.1) | 0 (0.0) | −3.8 | −6.9 |
| Under 5 years (n=84) | Malaria/anaemia | 38 (45.2) | 9 (10.7) | 13 (15.5) | −34.5 | −29.8 |
|  | Cough/respiratory | 2 (2.4) | 11 (13.1) | 14 (16.7) | 10.7 | 14.3 |
|  | Diarrhoea/vomiting | 1 (1.2) | 12 (14.3) | 10 (11.9) | 13.1 | 10.7 |
|  | Measles | 0 (0.0) | 0 (0.0) | 0 (0.0) | 0.0 | 0.0 |
|  | Malnutrition | 3 (3.6) | 2 (2.4) | 2 (2.4) | −1.2 | −1.2 |
|  | Accident | 0 (0.0) | 1 (1.2) | 2 (2.4) | 1.2 | 2.4 |
|  | Violence | 1 (1.2) | 0 (0.0) | 0 (0.0) | −1.2 | −1.2 |
|  | Complications during delivery | 26 (31.0) | 24 (28.6) | 22 (26.2) | −2.4 | −4.8 |
|  | HIV/TB | 1 (1.2) | 11 (13.1) | 0 (0.0) | 11.9 | −1.2 |
|  | Non-communicable | 3 (3.6) | 9 (10.7) | 8 (9.5) | 7.1 | 6.0 |
|  | Other | 4 (4.8) | 4 (4.8) | 13 (15.5) | 0.0 | 10.7 |
|  | Does not know | 5 (6.0) | 1 (1.2) | 0 (0.0) | −4.8 | −6.0 |
| 5 years and older (n=178) | Malaria/anaemia | 19 (10.7) | 8 (4.5) | 4 (2.2) | −6.2 | −8.4 |
|  | Cough/respiratory | 9 (5.1) | 7 (3.9) | 17 (9.6) | −1.1 | 4.5 |
|  | Diarrhoea/vomiting | 2 (1.1) | 6 (3.4) | 4 (2.2) | 2.2 | 1.1 |
|  | Measles | 0 (0.0) | 0 (0.0) | 0 (0.0) | 0.0 | 0.0 |
|  | Malnutrition | 3 (1.7) | 0 (0.0) | 2 (1.1) | −1.7 | −0.6 |
|  | Accident | 18 (10.1) | 13 (7.3) | 12 (6.7) | −2.8 | −3.4 |
|  | Violence | 4 (2.2) | 5 (2.8) | 3 (1.7) | 0.6 | −0.6 |
|  | Complications during delivery | 10 (5.6) | 7 (3.9) | 8 (4.5) | −1.7 | −1.1 |
| **Age group** | **Category** | **Clinician coding, n (%)** | **InterVA-5, n (%)** | **InSilicoVA, n (%)** | **InterVA-5 minus clinician coding, pp** | **InSilicoVA minus clinician coding, pp** |
|  | HIV/TB | 25 (14.0) | 49 (27.5) | 19 (10.7) | 13.5 | −3.4 |
|  | Non-communicable | 62 (34.8) | 67 (37.6) | 69 (38.8) | 2.8 | 3.9 |
|  | Other | 13 (7.3) | 9 (5.1) | 40 (22.5) | −2.2 | 15.2 |
|  | Does not know | 13 (7.3) | 7 (3.9) | 0 (0.0) | −3.4 | −7.3 |

A, individual agreement, Cohen’s kappa and CSMF accuracy against clinician coding in the algorithm cohort (paired deaths with a top cause from both algorithms); B, CSMFs by category from clinician coding and each algorithm’s top cause, with differences (algorithm minus clinician coding). The extended list without Oedema adds HIV/TB and Non-communicable to the 11 survey categories and omits Oedema, to which no algorithm cause maps (12 categories). Respondent answers keep the survey categories, so none is HIV/TB or Non-communicable; a respondent answer of Oedema counts as disagreement. InterVA-5 was run with the high HIV and high malaria settings; clinician “undetermined” and InterVA-5 indeterminate results are mapped to Does not know. CSMF accuracy is on a scale from 0 to 1; chance-corrected values are in Supplementary Table S11. CSMF, cause-specific mortality fraction; pp, percentage points; CI, confidence interval; 95% CIs are household-clustered percentile bootstrap intervals (10,000 resamples). Clinician coding is the reference standard.

At 5 years and older, InterVA-5 and InSilicoVA attributed 4.5% and 2.2% of deaths to Malaria/anaemia, compared with 10.7% by clinicians. At that age, InterVA-5 attributed 27.5% of deaths to HIV/TB, compared with 14.0% by clinicians and 10.7% by InSilicoVA. Under 5 years, CSMF accuracy was 0.56 for InterVA-5, 0.56 for InSilicoVA, and 0.73 for the respondent-reported cause. At 5 years and older, it was 0.81, 0.75, and 0.39, respectively.

## Discussion

### Principal findings

Scored on the survey’s own 11 categories, the respondent-reported cause agreed with clinician-coded VA for a minority of deaths at both ages, for a different reason at each age. Under 5 years, the categories included almost every clinician-coded cause, and disagreement arose within them. The respondent-reported distribution at that age was closer to clinician coding than random allocation, although its malaria/anaemia share was higher. At 5 years and older, approximately half of clinician-coded causes, chiefly non-communicable diseases and HIV disease, had no category. Respondents reported many of these deaths as malaria/anaemia and few as Other, and the respondent-reported distribution at that age was not distinguishable from random allocation.

The respondent-reported cause was also unstable: two answers from the same household agreed for fewer than half of deaths, and at 5 years and older re-asking raised agreement mainly through deaths placed in Other. InterVA-5 and InSilicoVA each reproduced the clinician-coded cause for fewer than half of deaths. The follow-up visit found that approximately a quarter of traced reported deaths were not validated.

### Coverage of the survey categories

At 5 years and older, much of the disagreement arose because the clinician-coded cause had no survey category, most often digestive or liver disease, cancer, HIV or a serious infection: respondents could agree with clinicians on these deaths only by choosing Other, and few did. Where a specific category existed, agreement at that age was closer to the under-5 level. As non-communicable diseases and HIV are major causes of adult death in Africa [36,37], a similar coverage gap is likely wherever comparable categories are used for these ages.

However, disagreement within the specific categories remained common at both ages, as in rural South Africa, where the informant’s opinion of the cause, recorded during the VA interview, agreed with InterVA-4 to a limited extent that varied by cause [13]. Although agreement was higher under 5 years, kappa remained approximately 0.2 at both ages: both sources placed many under-5 deaths in Malaria/anaemia, so much of their agreement at that age would have occurred by chance.

The combined malaria/anaemia response captured most deaths that clinicians attributed to malaria or anaemia, but it was also given for many other deaths. Clinicians attributed approximately half of these responses under 5 years, and four-fifths at 5 years and older, to other causes, and almost none to anaemia. This combination of high sensitivity and low PPV indicates that respondents used the response beyond the two causes it names. As a result, the proportion of deaths given the combined response exceeded the clinician-coded proportion of malaria or anaemia at both ages. At 5 years and older, this proportion cannot be interpreted as the proportion of deaths due to malaria or anaemia, because most of these deaths had an alternative clinician-coded cause.

At 5 years and older, the combined response was probably a default for deaths from illnesses that the list did not name: approximately half of these responses were deaths whose clinician-coded cause had no category, and respondents seldom chose Other for such deaths. Under 5 years, where almost every clinician-coded cause had a category, the additional combined responses may reflect deaths after fever that health workers had diagnosed as malaria, given the long-standing presumptive treatment of fever as malaria and its frequent overdiagnosis without laboratory confirmation [20–22]. The VA records gave this explanation little support: of the 26 under-5 combined responses with another clinician-coded cause, 12 had fever recorded and 3 a malaria diagnosis from a health worker, compared with 27 and 7 of the 28 whose clinician-coded cause was malaria or anaemia.

Under-detection of malaria by clinicians is a less likely explanation of the excess at 5 years and older than under 5 years, where it cannot be excluded. At 5 years and older, the excess would remain unless clinician sensitivity were near or below the lowest malaria sensitivities reported for computer-coded VA [38]. Under 5 years, moderate under-detection by clinicians would account for the whole excess (Supplementary Results), and that excess therefore cannot be put down to over-attribution by household respondents alone.

### Stability of respondent reports

The respondent-reported cause was not stable between visits: two answers from the same household, approximately six to eight months apart, agreed for fewer than half of deaths. The re-asked cause agreed with clinician coding more often than the baseline answer. Under 5 years, agreement rose within the specific categories; at 5 years and older, most additional agreements were deaths that both the re-asked cause and the clinician placed in Other, and the difference within the specific categories was not distinguishable from zero.

The answers may have changed because a different household member answered at the follow-up visit. The re-asked cause may then have agreed more often with clinician coding because the re-asked question and the VA interview were completed at the same visit, likely with the same household member, whose view of the cause may have been recorded in the narrative that clinicians read. Such a shared informant would raise agreement without a gain in accuracy. Neither a change of respondent nor a shared informant could be confirmed, because the respondent at each visit was not recorded.

### Computer-coded causes

At 5 years and older, InterVA-5 and InSilicoVA agreed with clinicians more often than respondents did, in part because the algorithms could assign non-communicable and HIV/TB causes, for which respondents had no category. The algorithms agreed with each other more often than with clinicians, because InSilicoVA uses the InterVA-5 symptom–cause probabilities as priors, so their errors are likely to be correlated.

Clinicians read the translated narratives, whereas the algorithms used only the structured items, a difference in inputs that may explain part of their disagreement with clinicians. In comparisons with physician coding in South Africa and Sierra Leone, both algorithms agreed less closely for individual deaths than for cause fractions [39,40], and in Sierra Leone a large language model applied to the narratives agreed with physicians more closely than either algorithm [40].

For the cause fractions that mortality surveys report, the algorithm distributions were closer to clinician coding than the respondent-reported distribution at 5 years and older, but further from it under 5 years (Table 3). At 5 years and older, both algorithms attributed fewer deaths to malaria/anaemia than clinicians did. InterVA-5 attributed approximately twice the clinician-coded proportion to HIV/TB, and remained above it with the low HIV setting (Supplementary Results). Among HIV-positive adults in South Africa, by contrast, computer-coded methods attributed fewer deaths to HIV than physicians did [41]. Analysts who use either algorithm for cause fractions should compare its malaria/anaemia and HIV/TB fractions with clinician coding of a subsample of deaths before use.

### Death validation

Most invalidated deaths were not listed again when their household was revisited. Such a death may have been an ineligible death counted at baseline, or may reflect a different respondent or an omission at the follow-up visit. The follow-up records cannot separate these explanations. Revisiting only households that reported a death can detect deaths reported in error and deaths omitted by those households, but rarely deaths omitted by households that reported none. Estimating all omitted deaths would need re-interviews in a sample of all surveyed households [42].

### Limitations

The main limitation is the median interval of 15.3 months from death to VA interview, beyond the one year after death within which repeat interviews support VA collection [43]. In rural South Africa, recall up to 12 months had little effect on cause assignment except for neonatal causes [44]. Recall beyond 12 months may have lowered agreement with clinician coding, with an unknown effect on the malaria/anaemia difference.

Clinician coding was itself an imperfect reference standard: two clinicians assigned the same survey category to approximately two-thirds of the 89 double-coded records, which means that part of any disagreement with clinician coding is error in the reference standard. As the purposive double-coded subset was more often rated low-certainty than single-coded records, its agreement may understate the reliability of single-coded records. The bias analysis could estimate only the clinician sensitivity at which the malaria/anaemia difference would disappear, because the only published clinician sensitivity for malaria in VA that we found [45] could not be reconciled with these data (Supplementary Results).

An unrecorded change of respondent between visits may have lowered agreement in the primary comparison. Of the 277 links, 53 were made by reviewed record matching, where an incorrect match would probably have lowered agreement. Of the validated deaths, 16 (5.5%) were lost to follow-up (Supplementary Results). If agreement differed in these deaths, the direction of the resulting bias is unknown.

The outcomes and the map of causes to survey categories were set with knowledge of earlier cross-tabulations of the same data.

### Implications for practice and research

Cause-of-death proportions from this question should not be reported for deaths at 5 years and older. In comparable settings, malaria mortality estimated from the combined malaria/anaemia response is likely to be overstated at these ages, and evaluations of malaria interventions that use it as an outcome should validate it against VA. Under 5 years, survey proportions need confirmation with VA before they inform programme decisions, and individual answers should not be used to assign causes.

Where causes of death inform the response, mortality surveys should include clinician-coded VA at the survey visit or within a year of death, and guidance for humanitarian mortality surveys should recommend it. Where only a short list is feasible, it should add categories for causes such as HIV/TB, digestive or liver disease, cancer and heart disease or stroke at 5 years and older and a neonatal-causes category under 5 years, separate malaria from anaemia, and retain Measles and Oedema; new categories need local terms [15] and measured agreement with VA before use [14]. InterVA-5 and InSilicoVA could make VA scalable, but should first be compared with clinician coding of a subsample of deaths.

These findings come from one holoendemic, conflict-affected setting; studies where malaria transmission is lower, in stable settings and with VA at the survey visit would show whether they hold elsewhere.

## Conclusion

In a retrospective mortality survey in eastern DRC, respondent-reported causes agreed with clinician-coded VA for a minority of deaths. At 5 years and older, approximately half of clinician-coded causes had no survey category, most deaths given the combined malaria/anaemia response had another clinician-coded cause, and the respondent-reported distribution was no closer to clinician coding than random allocation. In comparable settings, survey teams should not report the proportions of deaths in the survey categories at 5 years and older as a cause-of-death profile, and where causes of death inform decisions, mortality surveys should include clinician-coded VA conducted within a year of death.

## Declarations

### Contributors

LG, IC, and EG designed the study and developed the protocol, including the amendment for the follow-up visit. LG and MASM coordinated field data collection. JP conducted the data analysis. HJU provided technical and institutional support. MASM and AI coordinated operational aspects of the study. JP drafted the manuscript. All authors contributed to data interpretation and reviewed and approved the final manuscript. JP and LG accessed and verified the underlying data. JP is the guarantor and accepts full responsibility for the work and the conduct of the study, had access to the data, and controlled the decision to publish.

### Patient consent for publication

Not applicable.

### Ethics approval

This study involves human participants and was approved by the MSF Ethics Review Board (protocol 2216; protocol approved 22 March 2022, amendment adding the follow-up visit approved 26 August 2022) and the Research Ethics Committee of the University of Kisangani, DRC (UNIKIS/CER/007/2022; protocol approved March 2022, amendment approved October 2022). Participants gave informed consent to participate in the study before taking part (details in Methods, Ethical approval).

### Provenance and peer review

Not commissioned; externally peer reviewed.

### Data availability statement

Data used in this study are subject to restrictions arising from participant informed consent and General Data Protection Regulation (GDPR)-aligned privacy protections for identifying and potentially stigmatising health information, and cannot be deposited in a public repository. Anonymised individual-level data are available to qualified researchers upon request to the Epicentre Data Sharing Committee (https://epicentre.msf.org/en/our-projects/study-data-access-request), which reviews all requests independently of the study authors in accordance with Epicentre’s Data Sharing Policy (https://epicentre.msf.org/sites/default/files/2020-02/Epicentre-Data%20Sharing%20Policy-EN-2020.pdf). Analysis code is available at https://github.com/jpolonsky/va-angumu-2022, archived at Zenodo (https://doi.org/10.5281/zenodo.24777857).

## Acknowledgements

We thank the survey teams, the clinicians who coded the verbal autopsies, community leaders and the families in Angumu health zone who took part in the survey and the follow-up visit. We remember Professor Eric Sompwe Mukomena, Programme National de Lutte contre le Paludisme, Kinshasa, and head of the tropical medicine unit, University of Lubumbashi, who provided technical and institutional support to this study and sadly passed away before its publication.

## Author reflexivity statement

Supplied as supplementary material.

