## Supplementary material for "Respondent-reported cause of death compared with verbal autopsy in a conflict-affected setting, Ituri, Democratic Republic of the Congo: a validation study"

#### Supplementary Methods

##### Definitions used in death validation

A household comprised the people living under one person’s responsibility and sharing meals at least three times a week. A household member met this definition for at least one month during the recall period. A household representative was an adult aged 18 years or older who had lived in the household throughout the recall period.

Validation status was derived for each reported death from the first of these sources available: a death listed at the follow-up visit and attributed to the reported death; a VA record linked to the reported death; a follow-up visit to the household that did not list the death; and the field log of the follow-up visits. A follow-up visit was attributed to a reported household through the household identifier within the same health area, with GPS coordinates used only to confirm the attribution. Each death listed at a follow-up visit was attributed to at most one reported death, by probabilistic record matching on household and death identifiers, sex, age, date of death, and first name. A listed death was validated when the deceased was a household member and the date of death fell in the recall period, and was otherwise invalidated. Membership was recorded as membership in the month before death, which is stricter than the protocol definition; a death whose membership in that month was not confirmed was invalidated only when the field log had not recorded it as validated. The date of death was the date given at the follow-up visit, unless it differed by more than 31 days from both the baseline and the VA dates of death while those two dates agreed within 31 days, in which case their date was used; where only one other date was available, calendar events recalled at the visit decided between the two.

A reported death that was not listed at the follow-up visit but had a linked VA record was validated when the VA date of death fell in the recall period; membership was not recorded in the VA. A death whose household was visited but did not list it was invalidated. Where no follow-up record existed but the field log documented a visit, the death kept the status recorded in the field log (31 deaths, labelled field log only in Supplementary Table S1). A reported death was untraceable when no visit to its household was recorded; by protocol, this followed a failure to locate the household or to find an eligible respondent at either of two separate visits. Untraceable deaths were not investigated further. Deaths listed at a follow-up visit but attributed to no reported death were counted as deaths first recorded at the revisit when the date of death given at the visit fell in the recall period.

##### Record linkage, second interviews, and stillbirths

VA records were linked to reported deaths, whatever their validation status, in four steps. First, 224 records were linked through a look-up table compiled by hand that gave the VA record of each reported death. Second, 17 were linked by fuzzy matching, each candidate match reviewed and accepted record by record. Third, 22 were matched within the household that had reported the death, using the household as the blocking key, and each match was reviewed by hand. Fourth, 14 were reviewed matches: candidates compared on household, name, sex, age, and date of death, each accepted record by record.

In early December 2022, some deaths that had already had a VA interview were interviewed again. We classed 23 VA records as second interviews, using duplicate flags in the study database and an item-by-item comparison of the two records of each pair. Where one record of a pair was linked to a reported death, the other was the second interview. Of the 340 VA records, 63, including the second interviews, were not linked to a reported death and were excluded from every analysis (Supplementary Table S1c). Some of the 16 deaths lost to follow-up may have a VA record among them. A VA record was classed as a stillbirth when the neonatal module recorded that the baby never cried, moved, or breathed, or that the baby was born dead.

##### Sensitivity analyses

Six sensitivity analyses were run. Three changed the map. First, tuberculosis was mapped to Other, because respondents may not describe it as respiratory. Second, to test the inclusion of neonatal causes such as prematurity, Complications during delivery was restricted to intrapartum and obstetric causes. Third, clinician “undetermined” and respondent Does not know were excluded, to remove deaths without a cause. Fourth, to test the assumption that every combined response meant malaria, the combined response was compared with clinician-coded malaria alone. Fifth, in a quantitative bias analysis, we estimated the clinician sensitivity for malaria or anaemia at which the paired difference would disappear, to assess whether clinician under-detection could account for it. Sixth, to assess how far the InterVA-5 prior for HIV/AIDS deaths affected its HIV/TB proportion, InterVA-5 was run with the low HIV setting.

#### Algorithm settings

InSilicoVA was run for 50,000 iterations, discarding the first half and keeping every 20th draw. When the cause-specific mortality fraction of any cause above 0.02 failed the Heidelberger–Welch diagnostic, the package extended the chain, at most twice; the neonatal, child and adult fits were all extended to 200,000 iterations. In the adult fit, every such cause passed. In the neonatal fit, the fraction for neonatal sepsis (0.160) failed the stationarity test, with means of 0.153 and 0.166 in the first and second halves of the draws. In the child fit, the fraction for acute abdomen (0.037) had a Monte Carlo half-width of 0.004, above the test’s limit of a tenth of the mean. As a sensitivity analysis, InterVA-5 was also run with the low HIV setting, which fixes the prior proportion of HIV/AIDS-related deaths at 0.005. The VA age group followed the instrument module administered, before the recorded age.

#### Uncertainty, CSMF accuracy, and the bias analysis

Bootstrap resamples drew households with replacement. Bias-corrected intervals were computed beside the percentile intervals reported. Intervals for sensitivity and PPV are reported only where the denominator was at least 10 and the estimate lay strictly between 0% and 100%. CSMF accuracy is 1 minus the sum of absolute differences between the reference and compared CSMFs, divided by twice 1 minus the smallest reference CSMF [1]. On each list at least one clinician-coded CSMF was 0 (Measles and Oedema on the 11 categories, Measles on the 12), so CSMF accuracy equals 1 minus half the sum of absolute differences. Chance-corrected CSMF accuracy is (CSMF accuracy minus b) divided by (1 minus b). The benchmark b is the expected CSMF accuracy when each of the n deaths is allocated with equal probability to one of K categories, given the clinician-coded fractions. It was computed exactly from the binomial distribution of each category’s count and recomputed in each bootstrap resample; K is 11 for the respondent-reported cause and 12 for the algorithms. It adapts the random-allocation benchmark of Flaxman and colleagues, which averages over flat-Dirichlet true fractions [2], to the observed deaths. The benchmark treats all categories as possible, although no clinician-coded death was Measles or Oedema, and none under 5 years was Accident. The bias analysis corrected the observed clinician-coded proportion p as (p minus (1 minus specificity)) divided by (sensitivity plus specificity minus 1). The grid covered sensitivities of 0.20, 0.26, 0.30, 0.50, and 0.70 and specificities of 0.85, 0.90, 0.95, and 0.99. It included the sensitivity and specificity estimated for clinician-reviewed VA of deaths under 5 years in Siaya, western Kenya, against malaria-attributable mortality estimated from its relation with the entomological inoculation rate [3]. The sensitivity at which the paired difference reaches zero was calculated in closed form for each specificity. The death-to-VA interval ran from the VA date of death to the interview date, which was the date recorded on the VA form, or otherwise the date the form was opened.

### Supplementary Results

#### Death validation compared with the study report

The derived status classed 293 deaths as validated, compared with 291 in Annex 3 of the study report (Supplementary Table S1b). It classed 95 deaths as invalidated and 50 as untraceable, compared with 71 and 76 in Annex 3.

#### Alternative maps and clinician-coded malaria alone

Agreement on the 11 categories ranged from 31.8% to 38.8% across the three alternative maps (Supplementary Table S8). Under 5 years, it ranged from 38.4% to 51.2%, the lowest value with Complications during delivery restricted to intrapartum and obstetric causes. At 5 years and older, it ranged from 27.0% to 32.5%. With clinician-coded malaria alone as the comparator, the respondent-reported proportion was 34.5 pp higher (95% CI 27.6–41.4) (Supplementary Table S9).

#### Survey categories for the algorithms

On the 11 categories, InterVA-5 agreed with clinician coding for 55.0% (95% CI 49.1–60.8) of the 262 algorithm-cohort deaths. InSilicoVA agreed for 55.0% (95% CI 49.1–60.8), and the respondent-reported cause for 35.1% (95% CI 29.4–41.0) (Supplementary Table S10). Deaths placed in Other by both the algorithm and the clinician made up 30.2% of deaths for InterVA-5 and 29.8% for InSilicoVA, compared with 6.9% for the respondent-reported cause. On the extended list without Oedema, chance-corrected CSMF accuracy under 5 years was 0.27 (95% CI 0.03–0.43) for InterVA-5 and 0.27 (95% CI 0.06–0.46) for InSilicoVA, both above random allocation. At 5 years and older, it was 0.49 (95% CI 0.24–0.66) and 0.34 (95% CI 0.11–0.53), respectively (Supplementary Table S11).

#### InterVA-5 with the low HIV setting

With the low HIV setting, InterVA-5 attributed 23.6% of deaths at 5 years and older to HIV/TB, compared with 27.5% with the high setting and 14.0% by clinicians. Agreement of InterVA-5 with clinician coding at that age was 46.1% (95% CI 38.9–53.2; kappa 0.33), and CSMF accuracy 0.83, compared with 45.5%, 0.32, and 0.81 with the high setting.

#### Agreement by sex

Agreement on the 11 categories was 37.4% (95% CI 27.0–47.8; 34 of 91; kappa 0.24) among female deaths (Supplementary Table S12). Among male deaths, it was 34.1% (95% CI 27.3–41.2; 59 of 173; kappa 0.18).

#### Bias analysis by age and the values from western Kenya

At all ages combined, the paired difference fell to zero only at a clinician sensitivity of 0.28 to 0.39, for specificities of 0.85 to 0.99. Under 5 years, the paired difference fell to zero at a clinician sensitivity of 0.63 to 0.72 for specificities of 0.85 to 0.99 (Supplementary Table S9). At 5 years and older, it did so at 0.11 to 0.20 for specificities of 0.90 to 0.99. At 5 years and older with a specificity of 0.85, no such sensitivity exists, because the clinician-coded proportion (10.7%) was below the false-positive rate of 15%. A systematic review of computer-coded VA against minimally invasive tissue sampling or complete diagnostic autopsy, mostly in child deaths, reported sensitivities for malaria of 0.18 to 0.33 [4]. The under-5 thresholds lay above that range, whereas those at 5 years and older reached below it and overlapped its lower end. The values estimated in western Kenya (sensitivity 0.26, specificity 0.85) [3] cannot be reconciled with these data. With them, the implied true proportion of malaria or anaemia would be 276% under 5 years and negative (−39%) at 5 years and older.

#### Eligibility window, death-to-VA interval, and linkage

One of the 272 analytic records had a VA date of death after the household’s baseline interview date (Supplementary Table S13). In the paired cohort, the median interval from death to VA interview was 15.1 months (interquartile range 11.6–18.5; range 6.4–22.5). Of the 16 deaths lost to follow-up, 5 (31.2%) were under 5 years, compared with 66 of the 222 analytic-cohort deaths linked through the look-up table (29.7%) (Supplementary Table S3).

### Supplementary tables

**Supplementary Table S1. Death-validation outcomes by health area, reported deaths, Angumu health zone, 2022.**

| Health area | Reported deaths, n | Untraceable, n (% of reported) | Traced, n | Invalidated, n (% of traced) | Validated, n (% of reported) |
| --- | ---: | ---: | ---: | ---: | ---: |
| Abia | 29 | 6 (20.7) | 23 | 4 (17.4) | 19 (65.5) |
| Anzika | 18 | 6 (33.3) | 12 | 5 (41.7) | 7 (38.9) |
| Apala | 23 | 3 (13.0) | 20 | 5 (25.0) | 15 (65.2) |
| Ara | 13 | 0 (0.0) | 13 | 1 (7.7) | 12 (92.3) |
| Awasi | 17 | 2 (11.8) | 15 | 5 (33.3) | 10 (58.8) |
| Cawa | 23 | 3 (13.0) | 20 | 2 (10.0) | 18 (78.3) |
| Gengere | 23 | 5 (21.7) | 18 | 5 (27.8) | 13 (56.5) |
| Lanyi | 85 | 2 (2.4) | 83 | 30 (36.1) | 53 (62.4) |
| Linga | 24 | 0 (0.0) | 24 | 0 (0.0) | 24 (100.0) |
| Pakala | 25 | 11 (44.0) | 14 | 10 (71.4) | 4 (16.0) |
| Panyandong | 24 | 1 (4.2) | 23 | 3 (13.0) | 20 (83.3) |
| UA | 17 | 0 (0.0) | 17 | 1 (5.9) | 16 (94.1) |
| Ugodu-Zii | 77 | 6 (7.8) | 71 | 18 (25.4) | 53 (68.8) |
| Uyandu | 40 | 5 (12.5) | 35 | 6 (17.1) | 29 (72.5) |
| Total | 438 | 50 (11.4) | 388 | 95 (24.5) | 293 (66.9) |

Untraceable and validated deaths are percentages of reported deaths; invalidated deaths are percentages of traced deaths. Status derived for each death; evidence: a death row listed at the follow-up visit (253 deaths), a linked VA record alone (30), a household visit that did not re-list the death (74), the field log alone, with the crosswalk status kept (31), none (50). Supplementary Table S1b reconciles these counts with Annex 3 of the study report. VA, verbal autopsy.

**Supplementary Table S1b. Derived death-validation status against Annex 3 of the study report, by health area.**

| Health area | Reported deaths, n | Untraceable, derived / Annex 3 | Invalidated, derived / Annex 3 | Validated, derived / Annex 3 | Validated, difference |
| --- | ---: | ---: | ---: | ---: | ---: |
| Abia | 29 | 6 / 9 | 4 / 2 | 19 / 18 | +1 |
| Anzika | 18 | 6 / 9 | 5 / 2 | 7 / 7 | 0 |
| Apala | 23 | 3 / 4 | 5 / 4 | 15 / 15 | 0 |
| Ara | 13 | 0 / 0 | 1 / 1 | 12 / 12 | 0 |
| Awasi | 17 | 2 / 7 | 5 / 0 | 10 / 10 | 0 |
| Cawa | 23 | 3 / 4 | 2 / 2 | 18 / 17 | +1 |
| Gengere | 23 | 5 / 6 | 5 / 4 | 13 / 13 | 0 |
| Lanyi | 85 | 2 / 2 | 30 / 28 | 53 / 55 | −2 |
| Linga | 24 | 0 / 0 | 0 / 0 | 24 / 24 | 0 |
| Pakala | 25 | 11 / 16 | 10 / 5 | 4 / 4 | 0 |
| Panyandong | 24 | 1 / 1 | 3 / 2 | 20 / 21 | −1 |
| UA | 17 | 0 / 1 | 1 / 1 | 16 / 15 | +1 |
| Ugodu-Zii | 77 | 6 / 9 | 18 / 15 | 53 / 53 | 0 |
| Uyandu | 40 | 5 / 8 | 6 / 5 | 29 / 27 | +2 |
| Total | 438 | 50 / 76 | 95 / 71 | 293 / 291 | +2 |

Each cell gives the derived count and the Annex 3 count. Untraceable includes refused households. Annex 3 is reproduced as published (291 validated deaths).

**Supplementary Table S1c. Verbal autopsy records not linked to a death reported at baseline, by class.**

| VA records not linked to a reported death | VA records, n | Of which VA-recorded stillbirths, n |
| --- | ---: | ---: |
| Second interview | 23 | 0 |
| VA of a death first recorded at the revisit | 5 | 0 |
| Pending review | 3 | 0 |
| No candidate | 32 | 1 |
| Total | 63 | 1 |

Second interviews are repeat interviews of a death already interviewed; pending review are records whose match is undecided; no candidate are records with no accepted match. None enters any analysis.

**Supplementary Table S2. Mapping of clinician-coded and algorithm causes to the 11 survey categories, the extended list, and the alternative maps.**

| Source | Cause | Survey category (primary) | Extended category | Sensitivity (a): tuberculosis as Other | Sensitivity (b): narrow complications during delivery | Deaths, n (clinician: paired cohort, n=264; algorithms: InterVA-5 / InSilicoVA, n=262) | Rule |
|---|---|---|---|---|---|---:|---|
| Clinician coding (ICD-10-SMoL) | Anaemias | Malaria/anaemia | Malaria/anaemia | Malaria/anaemia | Malaria/anaemia | 4 | |
| | Malaria | Malaria/anaemia | Malaria/anaemia | Malaria/anaemia | Malaria/anaemia | 54 | |
| | Chronic lower respiratory diseases | Cough/respiratory | Cough/respiratory | Cough/respiratory | Cough/respiratory | 2 | Respiratory NCD: Cough/respiratory on both lists |
| | Diphteria | Cough/respiratory | Cough/respiratory | Cough/respiratory | Cough/respiratory | 0 | Coder-only (spelled as in the export) |
| | Malignant neoplasm of trachea, bronchus and lung | Cough/respiratory | Cough/respiratory | Cough/respiratory | Cough/respiratory | 1 | Respiratory NCD: Cough/respiratory on both lists |
| | Other and unspecified diseases of the respiratory system | Cough/respiratory | Cough/respiratory | Cough/respiratory | Cough/respiratory | 2 | |
| | Pneumonia | Cough/respiratory | Cough/respiratory | Cough/respiratory | Cough/respiratory | 6 | |
| | Tuberculosis | Cough/respiratory | HIV/TB | Other | Cough/respiratory | 12 | Tuberculosis: Cough/respiratory on the survey list, HIV/TB on the extended list, Other under sensitivity (a) |
| | Cholera | Diarrhoea/vomiting | Diarrhoea/vomiting | Diarrhoea/vomiting | Diarrhoea/vomiting | 0 | Coder-only (coder 1 of a single-coded record); diarrhoeal disease |
| | Other and unspecified diarrhoeal diseases | Diarrhoea/vomiting | Diarrhoea/vomiting | Diarrhoea/vomiting | Diarrhoea/vomiting | 3 | |
| | Protein-energy malnutrition | Malnutrition | Malnutrition | Malnutrition | Malnutrition | 7 | |
| | Accidental drowning and submersion | Accident | Accident | Accident | Accident | 5 | |
| | Alcohol poisoning | Accident | Accident | Accident | Accident | 1 | Unintentional injury |
| | Exposure to forces of nature | Accident | Accident | Accident | Accident | 1 | Unintentional injury |
| | Exposure to smoke, fire and flames | Accident | Accident | Accident | Accident | 1 | Unintentional injury |
| | Falls | Accident | Accident | Accident | Accident | 4 | |
| | Other and unspecified external causes | Accident | Accident | Accident | Accident | 3 | Unintentional injury; intent undetermined |

| Source | Cause | Survey category (primary) | Extended category | Sensitivity (a): tuberculosis as Other | Sensitivity (b): narrow complications during delivery | Deaths, n (clinician: paired cohort, n=264; algorithms: InterVA-5 / InSilicoVA, n=262) | Rule |
| --- | --- | --- | --- | --- | --- | ---: | --- |
| | Other and unspecified poisoning | Accident | Accident | Accident | Accident | 2 | Unintentional injury |
| | Road traffic accidents | Accident | Accident | Accident | Accident | 1 | |
| | Assault | Violence | Violence | Violence | Violence | 2 | |
| | Conflict and war | Violence | Violence | Violence | Violence | 2 | |
| | Intentional self-harm | Violence | Violence | Violence | Violence | 1 | self-harm coded Violence |
| | Birth trauma | Complications during delivery | Complications during delivery | Complications during delivery | Complications during delivery | 0 | neonatal cause |
| | Congenital hydrocephalus and spina bifida | Complications during delivery | Complications during delivery | Complications during delivery | Other | 1 | neonatal cause; Other under sensitivity (b) |
| | Disorders relating to length of gestation and fetal growth | Complications during delivery | Complications during delivery | Complications during delivery | Other | 2 | neonatal cause; Other under sensitivity (b) |
| | Fetus and newborn affected by maternal factors and by complications of pregnancy, labour and delivery | Complications during delivery | Complications during delivery | Complications during delivery | Complications during delivery | 4 | neonatal cause |
| | Indirect obstetric deaths | Complications during delivery | Complications during delivery | Complications during delivery | Other | 1 | maternal cause; Other under sensitivity (b) |
| | Intrauterine hypoxia and birth asphyxia | Complications during delivery | Complications during delivery | Complications during delivery | Complications during delivery | 0 | neonatal cause; coder-only |
| | Low birth weight | Complications during delivery | Complications during delivery | Complications during delivery | Other | 1 | neonatal cause (ICD-10 P07, as the gestation and fetal growth rows); Other under sensitivity (b) |
| | Maternal haemorrhage | Complications during delivery | Complications during delivery | Complications during delivery | Complications during delivery | 6 | |
| | Maternal sepsis | Complications during delivery | Complications during delivery | Complications during delivery | Complications during delivery | 1 | |
| | Obstructed labour | Complications during delivery | Complications during delivery | Complications during delivery | Complications during delivery | 1 | |
| | Other and unspecified congenital malformations | Complications during delivery | Complications during delivery | Complications during delivery | Other | 4 | neonatal cause; Other under sensitivity (b) |

| Source | Cause | Survey category (primary) | Extended category | Sensitivity (a): tuberculosis as Other | Sensitivity (b): narrow complications during delivery | Deaths, n (clinician: paired cohort, n=264; algorithms: InterVA-5 / InSilicoVA, n=262) | Rule |
| --- | --- | --- | --- | --- | --- | ---: | --- |
| | Other and unspecified disorders relating to length of gestation and fetal growth | Complications during delivery | Complications during delivery | Complications during delivery | Other | 2 | neonatal cause; Other under sensitivity (b) |
| | Other direct obstetric deaths | Complications during delivery | Complications during delivery | Complications during delivery | Complications during delivery | 1 | |
| | Pregnancy with abortive outcome | Complications during delivery | Complications during delivery | Complications during delivery | Other | 3 | maternal cause; Other under sensitivity (b) |
| | Prematurity | Complications during delivery | Complications during delivery | Complications during delivery | Other | 6 | neonatal cause; Other under sensitivity (b) |
| | Sepsis and other infectious conditions of the newborn | Complications during delivery | Complications during delivery | Complications during delivery | Other | 3 | neonatal cause; Other under sensitivity (b) |
| | HIV disease with tuberculosis | Other | HIV/TB | Other | Other | 3 | |
| | Human immunodeficiency virus [HIV] disease | Other | HIV/TB | Other | Other | 11 | |
| | Alzheimer’s disease, dementias | Other | Non-communicable | Other | Other | 0 | Coder-only |
| | Appendicitis | Other | Non-communicable | Other | Other | 1 | |
| | Cerebrovascular diseases | Other | Non-communicable | Other | Other | 1 | |
| | Diabetes mellitus | Other | Non-communicable | Other | Other | 5 | |
| | Diseases of the skin and subcutaneous tissue | Other | Non-communicable | Other | Other | 2 | |
| | Gastric and duodenal ulcer | Other | Non-communicable | Other | Other | 2 | |
| | Glomerular and renal tubulo-interstitial diseases | Other | Non-communicable | Other | Other | 1 | |
| | Hypertensive heart diseases | Other | Non-communicable | Other | Other | 1 | |
| | Ischaemic heart diseases | Other | Non-communicable | Other | Other | 4 | |
| | Liver cirrhosis | Other | Non-communicable | Other | Other | 4 | |
| | Malignant neoplasm of breast | Other | Non-communicable | Other | Other | 1 | |
| | Malignant neoplasm of colon, rectum and anus | Other | Non-communicable | Other | Other | 1 | |

| Source | Cause | Survey category (primary) | Extended category | Sensitivity (a): tuberculosis as Other | Sensitivity (b): narrow complications during delivery | Deaths, n (clinician: paired cohort, n=264; algorithms: InterVA-5 / InSilicoVA, n=262) | Rule |
| --- | --- | --- | --- | --- | --- | ---: | --- |
| | Malignant neoplasm of lip, oral cavity and pharynx | Other | Non-communicable | Other | Other | 1 | |
| | Malignant neoplasm of liver and intrahepatic bile ducts | Other | Non-communicable | Other | Other | 6 | |
| | Malignant neoplasm of meninges, brain and other parts of central nervous system | Other | Non-communicable | Other | Other | 0 | Coder-only |
| | Malignant neoplasm of other and unspecified parts of uterus | Other | Non-communicable | Other | Other | 1 | |
| | Malignant neoplasm of pancreas | Other | Non-communicable | Other | Other | 1 | |
| | Other and unspecified diseases of the genitourinary system | Other | Non-communicable | Other | Other | 1 | |
| | Other and unspecified malignant neoplasms | Other | Non-communicable | Other | Other | 7 | |
| | Other diseases of the digestive system | Other | Non-communicable | Other | Other | 16 | |
| | Other diseases of the nervous system | Other | Non-communicable | Other | Other | 3 | |
| | Other heart diseases | Other | Non-communicable | Other | Other | 4 | |
| | Other mental and behavioural disorders | Other | Non-communicable | Other | Other | 2 | |
| | I can’t find an appropriate code in the SMoL list | Other | Other | Other | Other | 0 | Coder-only |
| | Infections with a predominantly sexual mode of transmission | Other | Other | Other | Other | 1 | |
| | Meningitis | Other | Other | Other | Other | 3 | |
| | Other and unspecified infectious diseases | Other | Other | Other | Other | 3 | |
| | Rabies | Other | Other | Other | Other | 0 | Coder-only |
| | Septicaemia | Other | Other | Other | Other | 4 | |
| | Tetanus | Other | Other | Other | Other | 1 | |

| Source | Cause | Survey category (primary) | Extended category | Sensitivity (a): tuberculosis as Other | Sensitivity (b): narrow complications during delivery | Deaths, n (clinician: paired cohort, n=264; algorithms: InterVA-5 / InSilicoVA, n=262) | Rule |
| --- | --- | --- | --- | --- | --- | ---: | --- |
| | Typhoid and paratyphoid | Other | Other | Other | Other | 5 | Fever causes stay out of Malaria/anaemia |
| | Undetermined (clinician could not assign a cause) | Does not know | Does not know | Does not know | Does not know | 18 | No cause assigned by the clinician; kept in the denominator as Does not know |
| | Symptoms, signs and abnormal clinical and laboratory findings, not elsewhere classified | Does not know | Does not know | Does not know | Does not know | 0 | No cause assigned; coder-only |
| InterVA-5 / InSilicoVA | Anaemia of pregnancy | Malaria/anaemia | Malaria/anaemia | Malaria/anaemia | Malaria/anaemia | 1 / 0 | Anaemia cause |
| | Malaria | Malaria/anaemia | Malaria/anaemia | Malaria/anaemia | Malaria/anaemia | 16 / 17 | |
| | Severe anaemia | Malaria/anaemia | Malaria/anaemia | Malaria/anaemia | Malaria/anaemia | 0 / 0 | |
| | Acute resp infect incl pneumonia | Cough/respiratory | Cough/respiratory | Cough/respiratory | Cough/respiratory | 9 / 16 | |
| | Asthma | Cough/respiratory | Cough/respiratory | Cough/respiratory | Cough/respiratory | 0 / 0 | Respiratory NCD: Cough/respiratory on both lists |
| | Chronic obstructive pulmonary dis | Cough/respiratory | Cough/respiratory | Cough/respiratory | Cough/respiratory | 0 / 0 | Respiratory NCD: Cough/respiratory on both lists |
| | Pertussis | Cough/respiratory | Cough/respiratory | Cough/respiratory | Cough/respiratory | 7 / 13 | |
| | Respiratory neoplasms | Cough/respiratory | Cough/respiratory | Cough/respiratory | Cough/respiratory | 2 / 2 | Respiratory NCD: Cough/respiratory on both lists |
| | Pulmonary tuberculosis | Cough/respiratory | HIV/TB | Other | Cough/respiratory | 9 / 8 | As clinician-coded tuberculosis |
| | Diarrhoeal diseases | Diarrhoea/vomiting | Diarrhoea/vomiting | Diarrhoea/vomiting | Diarrhoea/vomiting | 18 / 14 | |
| | Measles | Measles | Measles | Measles | Measles | 0 / 0 | |
| | Severe malnutrition | Malnutrition | Malnutrition | Malnutrition | Malnutrition | 2 / 4 | |
| | Accid drowning and submersion | Accident | Accident | Accident | Accident | 3 / 3 | |
| | Accid expos to smoke fire & flame | Accident | Accident | Accident | Accident | 0 / 0 | |
| | Accid fall | Accident | Accident | Accident | Accident | 6 / 6 | |
| | Accid poisoning & noxious subs | Accident | Accident | Accident | Accident | 0 / 0 | |
| | Contact with venomous plant/animal | Accident | Accident | Accident | Accident | 1 / 1 | |

| Source | Cause | Survey category (primary) | Extended category | Sensitivity (a): tuberculosis as Other | Sensitivity (b): narrow complications during delivery | Deaths, n (clinician: paired cohort, n=264; algorithms: InterVA-5 / InSilicoVA, n=262) | Rule |
|---|---|---|---|---|---|---:|---|
| | Exposure to force of nature | Accident | Accident | Accident | Accident | 1 / 1 | |
| | Other and unspecified external CoD | Accident | Accident | Accident | Accident | 1 / 0 | Unintentional injury |
| | Other transport accident | Accident | Accident | Accident | Accident | 0 / 0 | |
| | Road traffic accident | Accident | Accident | Accident | Accident | 2 / 3 | |
| | Assault | Violence | Violence | Violence | Violence | 3 / 1 | |
| | Intentional self-harm | Violence | Violence | Violence | Violence | 2 / 2 | self-harm coded Violence |
| | Abortion-related death | Complications during delivery | Complications during delivery | Complications during delivery | Other | 1 / 0 | maternal cause; Other under sensitivity (b) |
| | Birth asphyxia | Complications during delivery | Complications during delivery | Complications during delivery | Complications during delivery | 5 / 3 | neonatal cause |
| | Congenital malformation | Complications during delivery | Complications during delivery | Complications during delivery | Other | 3 / 0 | neonatal cause; Other under sensitivity (b) |
| | Ectopic pregnancy | Complications during delivery | Complications during delivery | Complications during delivery | Other | 3 / 3 | maternal cause; Other under sensitivity (b) |
| | Fresh stillbirth | Complications during delivery | Complications during delivery | Complications during delivery | Complications during delivery | 0 / 1 | Stillbirth cause; rare as a top cause in the liveborn cohort |
| | Macerated stillbirth | Complications during delivery | Complications during delivery | Complications during delivery | Complications during delivery | 0 / 0 | Stillbirth cause; rare as a top cause in the liveborn cohort |
| | Neonatal pneumonia | Complications during delivery | Complications during delivery | Complications during delivery | Other | 0 / 0 | neonatal cause; Other under sensitivity (b) |
| | Neonatal sepsis | Complications during delivery | Complications during delivery | Complications during delivery | Other | 0 / 5 | neonatal cause; Other under sensitivity (b) |
| | Obstetric haemorrhage | Complications during delivery | Complications during delivery | Complications during delivery | Complications during delivery | 1 / 3 | |
| | Obstructed labour | Complications during delivery | Complications during delivery | Complications during delivery | Complications during delivery | 0 / 0 | |
| | Other and unspecified maternal CoD | Complications during delivery | Complications during delivery | Complications during delivery | Complications during delivery | 1 / 2 | Unspecified maternal cause kept under sensitivity (b) |
| | Other and unspecified neonatal CoD | Complications during delivery | Complications during delivery | Complications during delivery | Other | 0 / 0 | neonatal cause; Other under sensitivity (b) |
| | Pregnancy-induced hypertension | Complications during delivery | Complications during delivery | Complications during delivery | Complications during delivery | 0 / 0 | |
| | Pregnancy-related sepsis | Complications during delivery | Complications during delivery | Complications during delivery | Complications during delivery | 1 / 0 | |

| Source | Cause | Survey category (primary) | Extended category | Sensitivity (a): tuberculosis as Other | Sensitivity (b): narrow complications during delivery | Deaths, n (clinician: paired cohort, n=264; algorithms: InterVA-5 / InSilicoVA, n=262) | Rule |
|---|---|---|---|---|---|---:|---|
| | Prematurity | Complications during delivery | Complications during delivery | Complications during delivery | Other | 16 / 13 | neonatal cause; Other under sensitivity (b) |
| | Ruptured uterus | Complications during delivery | Complications during delivery | Complications during delivery | Complications during delivery | 0 / 0 | |
| | HIV/AIDS related death | Other | HIV/TB | Other | Other | 51 / 11 | |
| | Acute abdomen | Other | Non-communicable | Other | Other | 4 / 9 | |
| | Acute cardiac disease | Other | Non-communicable | Other | Other | 10 / 11 | |
| | Breast neoplasms | Other | Non-communicable | Other | Other | 1 / 0 | |
| | Diabetes mellitus | Other | Non-communicable | Other | Other | 5 / 7 | |
| | Digestive neoplasms | Other | Non-communicable | Other | Other | 13 / 11 | |
| | Epilepsy | Other | Non-communicable | Other | Other | 6 / 9 | |
| | Liver cirrhosis | Other | Non-communicable | Other | Other | 9 / 3 | |
| | Oral neoplasms | Other | Non-communicable | Other | Other | 0 / 0 | |
| | Other and unspecified NCD | Other | Non-communicable | Other | Other | 2 / 6 | |
| | Other and unspecified cardiac dis | Other | Non-communicable | Other | Other | 14 / 12 | |
| | Other and unspecified neoplasms | Other | Non-communicable | Other | Other | 0 / 0 | |
| | Renal failure | Other | Non-communicable | Other | Other | 2 / 3 | |
| | Reproductive neoplasms MF | Other | Non-communicable | Other | Other | 4 / 2 | |
| | Sickle cell with crisis | Other | Non-communicable | Other | Other | 6 / 4 | Sickle cell disease is an NCD, not Malaria/anaemia |
| | Stroke | Other | Non-communicable | Other | Other | 0 / 0 | |
| | Dengue fever | Other | Other | Other | Other | 0 / 0 | Fever causes stay out of Malaria/anaemia |
| | Haemorrhagic fever (non-dengue) | Other | Other | Other | Other | 0 / 1 | Fever causes stay out of Malaria/anaemia |
| | Meningitis and encephalitis | Other | Other | Other | Other | 4 / 8 | |
| | Other and unspecified infect dis | Other | Other | Other | Other | 5 / 40 | |
| | Sepsis (non-obstetric) | Other | Other | Other | Other | 4 / 4 | |
| | Tetanus | Other | Other | Other | Other | 0 / 0 | |

| Source | Cause | Survey category (primary) | Extended category | Sensitivity (a): tuberculosis as Other | Sensitivity (b): narrow complications during delivery | Deaths, n (clinician: paired cohort, n=264; algorithms: InterVA-5 / InSilicoVA, n=262) | Rule |
| --- | --- | --- | --- | --- | --- | ---: | --- |
| | Undetermined | Does not know | Does not know | Does not know | Does not know | 8 / 0 | InterVA-5 indeterminate result coded Does not know |

Clinician-coded deaths are in the paired cohort (264 deaths); algorithm deaths are top causes in the algorithm cohort (262 deaths). Causes with no deaths are listed so that the map is complete. The extended list moves causes otherwise mapped to Other into HIV/TB and Non-communicable, and moves tuberculosis from Cough/respiratory to HIV/TB. Alternative map (a) maps tuberculosis to Other; (b) restricts Complications during delivery to intrapartum and obstetric causes. The map was drawn up after results on an earlier, broader grouping of causes were known and with knowledge of the 11-category cross-tabulation. ICD-10-SMoL, International Classification of Diseases, 10th revision, Start-up Mortality List; NCD, non-communicable disease.

**Supplementary Table S3. Characteristics of linked deaths by linkage method and of deaths lost to follow-up.**

| Characteristic | Category | Linked, crosswalk (n=222), n (%) | Linked, fuzzy match (n=15), n (%) | Linked, household-confirmed (n=22), n (%) | Linked, reviewed match (n=13), n (%) | Lost to follow-up (n=16), n (%) |
| --- | --- | ---: | ---: | ---: | ---: | ---: |
| Age group | Under 5 years | 66 (29.7) | 6 (40.0) | 7 (31.8) | 8 (61.5) | 5 (31.2) |
| | 5 years and older | 156 (70.3) | 9 (60.0) | 15 (68.2) | 5 (38.5) | 11 (68.8) |
| Sex | Female | 73 (32.9) | 6 (40.0) | 6 (27.3) | 8 (61.5) | 6 (37.5) |
| | Male | 149 (67.1) | 9 (60.0) | 16 (72.7) | 5 (38.5) | 10 (62.5) |
| Health area | Abia | 17 (7.7) | 0 (0.0) | 1 (4.5) | 1 (7.7) | 0 (0.0) |
| | Anzika | 5 (2.3) | 1 (6.7) | 0 (0.0) | 1 (7.7) | 0 (0.0) |
| | Apala | 15 (6.8) | 0 (0.0) | 0 (0.0) | 0 (0.0) | 0 (0.0) |
| | Ara | 12 (5.4) | 0 (0.0) | 0 (0.0) | 0 (0.0) | 0 (0.0) |
| | Awasi | 0 (0.0) | 8 (53.3) | 1 (4.5) | 0 (0.0) | 0 (0.0) |
| | Cawa | 13 (5.9) | 3 (20.0) | 0 (0.0) | 1 (7.7) | 0 (0.0) |
| | Gengere | 11 (5.0) | 0 (0.0) | 0 (0.0) | 0 (0.0) | 2 (12.5) |
| | Lanyi | 47 (21.2) | 0 (0.0) | 0 (0.0) | 1 (7.7) | 5 (31.2) |
| | Linga | 24 (10.8) | 0 (0.0) | 0 (0.0) | 0 (0.0) | 0 (0.0) |
| | Pakala | 0 (0.0) | 1 (6.7) | 1 (4.5) | 1 (7.7) | 1 (6.2) |
| | Panyandong | 0 (0.0) | 0 (0.0) | 17 (77.3) | 1 (7.7) | 2 (12.5) |
| | UA | 14 (6.3) | 0 (0.0) | 0 (0.0) | 1 (7.7) | 0 (0.0) |
| | Ugodu-Zii | 45 (20.3) | 1 (6.7) | 2 (9.1) | 0 (0.0) | 3 (18.8) |
| | Uyandu | 19 (8.6) | 1 (6.7) | 0 (0.0) | 6 (46.2) | 3 (18.8) |

Linked deaths are the 272 deaths of the analytic cohort, by linkage step (crosswalk, fuzzy matching, matching within the household, reviewed match); deaths lost to follow-up are the 16 validated deaths without a linked VA record. Percentages use the column total. VA, verbal autopsy.

**Supplementary Table S4. Respondent-reported category against clinician-coded category on the extended list, by age, 264 paired deaths.**

| Age group | Respondent-reported category | Malaria/anaemia | Cough/respiratory | Diarrhoea/vomiting | Measles | Malnutrition | Oedema | Accident | Violence | Complications during delivery | HIV/TB | Non-communicable | Other | Does not know | Total |
| --- | --- | ---: | ---: | ---: | ---: | ---: | ---: | ---: | ---: | ---: | ---: | ---: | ---: | ---: | ---: |
| All ages (n=264) | Malaria/anaemia | 44 | 6 | 3 | 0 | 4 | 0 | 6 | 1 | 12 | 15 | 37 | 6 | 11 | 145 |
| | Cough/respiratory | 1 | 1 | 0 | 0 | 1 | 0 | 0 | 0 | 3 | 5 | 3 | 5 | 1 | 20 |
| | Diarrhoea/vomiting | 3 | 1 | 0 | 0 | 0 | 0 | 1 | 1 | 0 | 2 | 3 | 0 | 3 | 14 |
| | Measles | 0 | 0 | 0 | 0 | 0 | 0 | 0 | 0 | 0 | 1 | 0 | 0 | 0 | 1 |
| | Malnutrition | 1 | 0 | 0 | 0 | 1 | 0 | 0 | 0 | 0 | 0 | 0 | 0 | 0 | 2 |
| | Oedema | 0 | 0 | 0 | 0 | 0 | 0 | 1 | 0 | 0 | 0 | 1 | 3 | 0 | 5 |
| | Accident | 5 | 0 | 0 | 0 | 1 | 0 | 9 | 2 | 0 | 0 | 3 | 0 | 0 | 20 |
| | Violence | 0 | 0 | 0 | 0 | 0 | 0 | 0 | 0 | 0 | 0 | 0 | 0 | 0 | 0 |
| | Complications during delivery | 2 | 0 | 0 | 0 | 0 | 0 | 0 | 0 | 16 | 1 | 1 | 1 | 0 | 21 |
| | Other | 2 | 2 | 0 | 0 | 0 | 0 | 1 | 1 | 3 | 1 | 15 | 2 | 3 | 30 |
| | Does not know | 0 | 1 | 0 | 0 | 0 | 0 | 0 | 0 | 2 | 1 | 2 | 0 | 0 | 6 |
| Under 5 years (n=86) | Malaria/anaemia | 28 | 2 | 1 | 0 | 2 | 0 | 0 | 0 | 10 | 1 | 3 | 2 | 5 | 54 |
| | Cough/respiratory | 1 | 0 | 0 | 0 | 0 | 0 | 0 | 0 | 2 | 0 | 0 | 0 | 0 | 3 |
| | Diarrhoea/vomiting | 2 | 0 | 0 | 0 | 0 | 0 | 0 | 0 | 0 | 0 | 0 | 0 | 0 | 2 |
| | Measles | 0 | 0 | 0 | 0 | 0 | 0 | 0 | 0 | 0 | 0 | 0 | 0 | 0 | 0 |
| | Malnutrition | 1 | 0 | 0 | 0 | 1 | 0 | 0 | 0 | 0 | 0 | 0 | 0 | 0 | 2 |
| | Oedema | 0 | 0 | 0 | 0 | 0 | 0 | 0 | 0 | 0 | 0 | 0 | 1 | 0 | 1 |
| | Accident | 3 | 0 | 0 | 0 | 1 | 0 | 0 | 1 | 0 | 0 | 0 | 0 | 0 | 5 |
| | Violence | 0 | 0 | 0 | 0 | 0 | 0 | 0 | 0 | 0 | 0 | 0 | 0 | 0 | 0 |
| | Complications during delivery | 2 | 0 | 0 | 0 | 0 | 0 | 0 | 0 | 12 | 0 | 0 | 1 | 0 | 15 |
| | Other | 2 | 0 | 0 | 0 | 0 | 0 | 0 | 0 | 1 | 0 | 0 | 0 | 0 | 3 |
| | Does not know | 0 | 0 | 0 | 0 | 0 | 0 | 0 | 0 | 1 | 0 | 0 | 0 | 0 | 1 |
| 5 years and older (n=178) | Malaria/anaemia | 16 | 4 | 2 | 0 | 2 | 0 | 6 | 1 | 2 | 14 | 34 | 4 | 6 | 91 |
| | Cough/respiratory | 0 | 1 | 0 | 0 | 1 | 0 | 0 | 0 | 1 | 5 | 3 | 5 | 1 | 17 |
| | Diarrhoea/vomiting | 1 | 1 | 0 | 0 | 0 | 0 | 1 | 1 | 0 | 2 | 3 | 0 | 3 | 12 |
| | Measles | 0 | 0 | 0 | 0 | 0 | 0 | 0 | 0 | 0 | 1 | 0 | 0 | 0 | 1 |
| | Malnutrition | 0 | 0 | 0 | 0 | 0 | 0 | 0 | 0 | 0 | 0 | 0 | 0 | 0 | 0 |
| | Oedema | 0 | 0 | 0 | 0 | 0 | 0 | 1 | 0 | 0 | 0 | 1 | 2 | 0 | 4 |
| | Accident | 2 | 0 | 0 | 0 | 0 | 0 | 9 | 1 | 0 | 0 | 3 | 0 | 0 | 15 |
| | Violence | 0 | 0 | 0 | 0 | 0 | 0 | 0 | 0 | 0 | 0 | 0 | 0 | 0 | 0 |
| | Complications during delivery | 0 | 0 | 0 | 0 | 0 | 0 | 0 | 0 | 4 | 1 | 1 | 0 | 0 | 6 |
| | Other | 0 | 2 | 0 | 0 | 0 | 0 | 1 | 1 | 2 | 1 | 15 | 2 | 3 | 27 |
| | Does not know | 0 | 1 | 0 | 0 | 0 | 0 | 0 | 0 | 1 | 1 | 2 | 0 | 0 | 5 |

Rows give the respondent-reported category and columns the clinician-coded category on the extended list (the 11 survey categories with HIV/TB and Non-communicable formed from causes otherwise mapped to Other, and tuberculosis moved to HIV/TB). Respondents had no HIV/TB or Non-communicable category. Cells give the number of deaths.

**Supplementary Table S5. Sensitivity and positive predictive value of respondent-reported categories against clinician coding, by age, 264 paired deaths.**

| Age group | Survey category | Sensitivity, % (concordant/clinician-coded; 95% CI) | PPV, % (concordant/respondent-reported; 95% CI) |
| --- | --- | ---: | ---: |
| All ages | Malaria/anaemia | 75.9 (44/58; 64.3–86.4) | 30.3 (44/145; 23.1–37.6) |
| | Cough/respiratory | 21.7 (5/23; 5.3–40.0) | 25.0 (5/20; 6.7–45.8) |
| | Diarrhoea/vomiting | 0.0 (0/3) | 0.0 (0/14) |
| | Measles | Not applicable (no clinician-coded deaths) | 0.0 (0/1) |
| | Malnutrition | 14.3 (1/7) | 50.0 (1/2) |
| | Oedema | Not applicable (no clinician-coded deaths) | 0.0 (0/5) |
| | Accident | 50.0 (9/18; 26.7–75.0) | 45.0 (9/20; 22.7–69.2) |
| | Violence | 0.0 (0/5) | Not defined (no respondent-reported deaths) |
| | Complications during delivery | 44.4 (16/36; 25.6–61.8) | 76.2 (16/21; 53.8–93.8) |
| | Other | 18.8 (18/96; 11.2–26.9) | 60.0 (18/30; 42.1–77.3) |
| | Does not know | 0.0 (0/18) | 0.0 (0/6) |
| Under 5 years | Malaria/anaemia | 71.8 (28/39; 56.8–85.4) | 51.9 (28/54; 38.8–64.7) |
| | Cough/respiratory | 0.0 (0/2) | 0.0 (0/3) |
| | Diarrhoea/vomiting | 0.0 (0/1) | 0.0 (0/2) |
| | Measles | Not applicable (no clinician-coded deaths) | Not defined (no respondent-reported deaths) |
| | Malnutrition | 25.0 (1/4) | 50.0 (1/2) |
| | Oedema | Not applicable (no clinician-coded deaths) | 0.0 (0/1) |
| | Accident | Not applicable (no clinician-coded deaths) | 0.0 (0/5) |
| | Violence | 0.0 (0/1) | Not defined (no respondent-reported deaths) |
| | Complications during delivery | 46.2 (12/26; 22.7–66.7) | 80.0 (12/15) |
| | Other | 0.0 (0/8) | 0.0 (0/3) |
| | Does not know | 0.0 (0/5) | 0.0 (0/1) |
| 5 years and older | Malaria/anaemia | 84.2 (16/19) | 17.6 (16/91; 10.2–25.5) |
| | Cough/respiratory | 23.8 (5/21; 5.9–43.8) | 29.4 (5/17; 8.3–53.3) |
| | Diarrhoea/vomiting | 0.0 (0/2) | 0.0 (0/12) |
| | Measles | Not applicable (no clinician-coded deaths) | 0.0 (0/1) |
| | Malnutrition | 0.0 (0/3) | Not defined (no respondent-reported deaths) |
| | Oedema | Not applicable (no clinician-coded deaths) | 0.0 (0/4) |
| | Accident | 50.0 (9/18; 26.1–73.3) | 60.0 (9/15; 31.8–88.9) |
| | Violence | 0.0 (0/4) | Not defined (no respondent-reported deaths) |
| | Complications during delivery | 40.0 (4/10; 9.1–75.0) | 66.7 (4/6) |
| | Other | 20.5 (18/88; 12.1–29.3) | 66.7 (18/27; 48.1–83.8) |
| | Does not know | 0.0 (0/13) | 0.0 (0/5) |

Sensitivity is the number of deaths assigned a category by both sources divided by the number in that clinician-coded category; PPV divides the same number by the number in that respondent-reported category. Intervals are shown only where the denominator was at least 10 and the estimate lay strictly between 0% and 100%. No death was clinician-coded to Measles or Oedema. PPV, positive predictive value; CI, confidence interval; 95% CIs are household-clustered percentile bootstrap intervals (10,000 resamples).

**Supplementary Table S6. CSMF accuracy of the respondent-reported distribution on the 11 survey categories, with chance-corrected values, by age.**

| Metric | Age group | Respondent-reported vs clinician coding |
| --- | --- | ---: |
| CSMF accuracy (95% CI) | All ages (n=264) | 0.60 (0.53–0.65) |
| | Under 5 years (n=86) | 0.73 (0.61–0.83) |
| | 5 years and older (n=178) | 0.51 (0.43–0.58) |
| Random-allocation benchmark (95% CI) | All ages (n=264) | 0.55 (0.50–0.58) |
| | Under 5 years (n=86) | 0.41 (0.33–0.47) |
| | 5 years and older (n=178) | 0.53 (0.47–0.57) |
| Chance-corrected CSMF accuracy (95% CI) | All ages (n=264) | 0.11 (−0.07 to 0.27) |
| | Under 5 years (n=86) | 0.55 (0.30–0.73) |
| | 5 years and older (n=178) | −0.04 (−0.21 to 0.13) |

CSMF accuracy compares the respondent-reported and clinician-coded distributions on a scale from 0 to 1. The random-allocation benchmark b is the expected CSMF accuracy of allocating the same deaths at random to the 11 categories (Supplementary Methods); chance-corrected CSMF accuracy is (CSMF accuracy minus b) divided by (1 minus b). CSMF, cause-specific mortality fraction; CI, confidence interval; 95% CIs are household-clustered percentile bootstrap intervals (10,000 resamples).

**Supplementary Table S7. Agreement between two clinicians on 89 double-coded records (a), and characteristics of double-coded and single-coded records (b).**

***a***

| Resolution | Double-coded records, n | Same category or cause, % (95% CI) | Cohen’s kappa (95% CI) |
| --- | ---: | ---: | ---: |
| Survey’s 11 categories | 89 | 65.2 (54.1–75.0) | 0.56 (0.42–0.69) |
| Extended list (13 categories) | 89 | 58.4 (47.0–68.8) | 0.52 (0.38–0.64) |
| Exact ICD-10-SMoL cause | 89 | 44.9 (33.7–55.7) | 0.42 (0.31–0.53) |

***b***

| Characteristic | Category | Double-coded (n=89), n (%) | Single-coded (n=174), n (%) | No first-coder code (n=9), n (%) |
| --- | --- | ---: | ---: | ---: |
| Health area | Lanyi or Ugodu-Zii | 77 (86.5) | 13 (7.5) | 6 (66.7) |
| | Other health areas | 12 (13.5) | 161 (92.5) | 3 (33.3) |
| Age group | Under 5 years | 15 (16.9) | 71 (40.8) | 1 (11.1) |
| | 5 years and older | 74 (83.1) | 103 (59.2) | 8 (88.9) |
| First coder’s certainty | High | 47 (52.8) | 117 (67.2) | 0 (0.0) |
| | Low | 37 (41.6) | 50 (28.7) | 0 (0.0) |
| | Not recorded | 5 (5.6) | 7 (4.0) | 9 (100.0) |
| First coder’s rating of the narrative | Adequate | 41 (46.1) | 99 (56.9) | 0 (0.0) |
| | Inadequate | 40 (44.9) | 61 (35.1) | 0 (0.0) |
| | Not recorded | 8 (9.0) | 14 (8.0) | 9 (100.0) |

a, agreement between the two clinicians’ causes on the 11 survey categories, the extended list, and the exact ICD-10-SMoL cause; b, double-coded and single-coded records and records with no first-coder code, among the 272 analytic records. The double-coded records are a purposive, non-random subset; their agreement describes the reliability of the reference standard and is not a benchmark for the algorithms. ICD-10-SMoL, International Classification of Diseases, 10th revision, Start-up Mortality List; CI, confidence interval; 95% CIs are household-clustered percentile bootstrap intervals (10,000 resamples).

**Supplementary Table S8. Agreement between respondent-reported and clinician-coded causes under three alternative maps, by age.**

| Analysis | Metric | All ages | Under 5 years | 5 years and older |
| --- | --- | ---: | ---: | ---: |
| Primary map (for reference) | Individual agreement, % (95% CI) | 35.2 (29.4–41.2); n=264 | 47.7 (36.8–58.1); n=86 | 29.2 (22.9–35.8); n=178 |
| Primary map (for reference) | Cohen’s kappa (95% CI) | 0.20 (0.14–0.27); n=264 | 0.20 (0.06–0.34); n=86 | 0.16 (0.10–0.23); n=178 |
| Primary map (for reference) | Clinician-coded cause in Other (coverage gap), % (95% CI) | 36.4 (30.6–42.2) | 9.3 (3.5–15.7) | 49.4 (42.2–56.5) |
| Primary map (for reference) | Agreement where the clinician-coded cause has a specific category, % (95% CI) | 50.0 (41.9–57.7); n=150 | 56.2 (44.3–67.1); n=73 | 44.2 (33.8–55.8); n=77 |
| (a) Tuberculosis coded Other | Individual agreement, % (95% CI) | 33.7 (28.0–39.5); n=264 | 47.7 (36.8–58.1); n=86 | 27.0 (20.8–33.3); n=178 |
| (a) Tuberculosis coded Other | Cohen’s kappa (95% CI) | 0.18 (0.12–0.25); n=264 | 0.20 (0.06–0.34); n=86 | 0.13 (0.07–0.19); n=178 |
| (a) Tuberculosis coded Other | Clinician-coded cause in Other (coverage gap), % (95% CI) | 40.9 (34.9–46.9) | 9.3 (3.5–15.7) | 56.2 (48.9–63.1) |
| (a) Tuberculosis coded Other | Agreement where the clinician-coded cause has a specific category, % (95% CI) | 51.4 (43.2–59.6); n=138 | 56.2 (44.3–67.1); n=73 | 46.2 (33.8–58.5); n=65 |
| (b) Complications during delivery narrowed to intrapartum/obstetric causes | Individual agreement, % (95% CI) | 31.8 (26.4–37.5); n=264 | 38.4 (28.4–48.3); n=86 | 28.7 (22.3–35.2); n=178 |
| (b) Complications during delivery narrowed to intrapartum/obstetric causes | Cohen’s kappa (95% CI) | 0.16 (0.10–0.22); n=264 | 0.11 (0.00–0.21); n=86 | 0.16 (0.09–0.22); n=178 |
| (b) Complications during delivery narrowed to intrapartum/obstetric causes | Clinician-coded cause in Other (coverage gap), % (95% CI) | 45.1 (39.3–50.9) | 34.9 (25.3–44.8) | 50.0 (42.8–57.1) |
| (b) Complications during delivery narrowed to intrapartum/obstetric causes | Agreement where the clinician-coded cause has a specific category, % (95% CI) | 51.2 (42.4–60.0); n=127 | 62.7 (49.0–76.5); n=51 | 43.4 (32.9–53.9); n=76 |
| (d) Clinician-undetermined and respondent ‘Does not know’ excluded | Individual agreement, % (95% CI) | 38.8 (32.6–45.0); n=240 | 51.2 (40.0–62.0); n=80 | 32.5 (25.5–39.8); n=160 |
| (d) Clinician-undetermined and respondent ‘Does not know’ excluded | Cohen’s kappa (95% CI) | 0.23 (0.16–0.30); n=240 | 0.23 (0.07–0.38); n=80 | 0.19 (0.12–0.26); n=160 |
| (d) Clinician-undetermined and respondent ‘Does not know’ excluded | Clinician-coded cause in Other (coverage gap), % (95% CI) | 39.2 (33.1–45.3) | 10.0 (3.8–17.3) | 53.8 (46.4–61.0) |
| (d) Clinician-undetermined and respondent ‘Does not know’ excluded | Agreement where the clinician-coded cause has a specific category, % (95% CI) | 51.4 (43.3–59.6); n=146 | 56.9 (45.1–68.5); n=72 | 45.9 (35.1–58.1); n=74 |

Alternative maps: (a) tuberculosis mapped to Other; (b) Complications during delivery restricted to intrapartum and obstetric causes; (d) clinician “undetermined” and respondent Does not know excluded. The primary map is shown for reference. The coverage gap is the proportion of paired deaths whose clinician-coded cause was mapped to Other. CI, confidence interval; 95% CIs are household-clustered percentile bootstrap intervals (10,000 resamples).

**Supplementary Table S9. Malaria/anaemia paired difference with clinician-coded malaria alone (a), and quantitative bias analysis of clinician sensitivity and specificity (b).**

***a***

| Analysis | Age group | Paired deaths, n | Combined malaria/anaemia response, % | Clinician-coded comparator, % | Difference (respondent-reported minus clinician-coded), pp (95% CI) |
| --- | --- | ---: | ---: | ---: | ---: |
| Primary: combined malaria/anaemia response vs clinician-coded malaria or anaemia | All ages | 264 | 54.9 | 22.0 | 33.0 (26.1–39.9) |
| | Under 5 years | 86 | 62.8 | 45.3 | 17.4 (3.6–30.6) |
| | 5 years and older | 178 | 51.1 | 10.7 | 40.4 (32.8–48.1) |
| Presumed malaria: combined response vs clinician-coded malaria alone | All ages | 264 | 54.9 | 20.5 | 34.5 (27.6–41.4) |
| | Under 5 years | 86 | 62.8 | 44.2 | 18.6 (4.8–31.8) |
| | 5 years and older | 178 | 51.1 | 9.0 | 42.1 (34.6–49.7) |

***b***

| Age group | Clinician specificity | Clinician sensitivity for malaria/anaemia | Implied true malaria/anaemia share, % (95% CI) | Implied share outside 0-100% | Difference (respondent-reported minus implied), pp (95% CI) |
|---|---|---|---|---|---|
| All ages | 0.85 | 0.20 | 139.4 (42.2–241.2) | Yes | −84.5 (−184.3 to 11.5) |
| | | 0.26 | 63.4 (19.2–109.6) | No | −8.4 (−53.6 to 35.2) |
| | | 0.30 | 46.5 (14.1–80.4) | No | 8.5 (−24.5 to 40.3) |
| | | 0.50 | 19.9 (6.0–34.5) | No | 35.0 (21.0–49.1) |
| | | 0.70 | 12.7 (3.8–21.9) | No | 42.3 (32.6–52.0) |
| | | 0.28 (difference reaches zero) | 54.9 | No | 0 |
| | 0.90 | 0.20 | 119.7 (71.1–170.6) | Yes | −64.8 (−114.3 to −16.8) |
| | | 0.26 | 74.8 (44.4–106.6) | No | −19.9 (−50.8 to 9.9) |
| | | 0.30 | 59.8 (35.6–85.3) | No | −4.9 (−29.4 to 18.8) |
| | | 0.50 | 29.9 (17.8–42.6) | No | 25.0 (12.5–37.5) |
| | | 0.70 | 19.9 (11.9–28.4) | No | 35.0 (25.9–44.1) |
| | | 0.32 (difference reaches zero) | 54.9 | No | 0 |
| | 0.95 | 0.20 | 113.1 (80.7–147.1) | Yes | −58.2 (−91.2 to −26.4) |
| | | 0.26 | 80.8 (57.7–105.0) | No | −25.9 (−49.2 to −3.2) |
| | | 0.30 | 67.9 (48.4–88.2) | No | −13.0 (−32.5 to 6.2) |
| | | 0.50 | 37.7 (26.9–49.0) | No | 17.2 (6.0–28.5) |
| | | 0.70 | 26.1 (18.6–33.9) | No | 28.8 (20.2–37.5) |
| | | 0.36 (difference reaches zero) | 54.9 | No | 0 |
| | 0.99 | 0.20 | 110.4 (84.8–137.2) | Yes | −55.4 (−81.2 to −30.4) |
| | | 0.26 | 83.9 (64.4–104.2) | No | −29.0 (−48.5 to −9.8) |
| | | 0.30 | 72.3 (55.6–89.9) | No | −17.4 (−34.2 to −0.7) |
| | | 0.50 | 42.8 (32.9–53.2) | No | 12.1 (1.7–22.7) |
| | | 0.70 | 30.4 (23.3–37.8) | No | 24.5 (16.3–32.8) |
| | | 0.39 (difference reaches zero) | 54.9 | No | 0 |
| Under 5 years | 0.85 | 0.20 | 607.0 (398.8–816.3) | Yes | −544.2 (−751.2 to −340.9) |
| | | 0.26 | 275.9 (181.3–371.0) | Yes | −213.1 (−305.9 to −122.6) |
| | | 0.30 | 202.3 (132.9–272.1) | Yes | −139.5 (−207.0 to −73.6) |
| | | 0.50 | 86.7 (57.0–116.6) | No | −23.9 (−53.6 to 5.1) |
| | | 0.70 | 55.2 (36.3–74.2) | No | 7.6 (−12.2 to 27.1) |
| | | 0.63 (difference reaches zero) | 62.8 | No | 0 |
| | 0.90 | 0.20 | 353.5 (249.4–458.1) | Yes | −290.7 (−393.0 to −190.7) |
| | | 0.26 | 220.9 (155.9–286.3) | Yes | −158.1 (−221.3 to −96.3) |
| | | 0.30 | 176.7 (124.7–229.1) | Yes | −114.0 (−164.9 to −64.1) |
| | | 0.50 | 88.4 (62.3–114.5) | No | −25.6 (−51.7 to 0.3) |
| | | 0.70 | 58.9 (41.6–76.4) | No | 3.9 (−14.7 to 21.9) |
| | | 0.66 (difference reaches zero) | 62.8 | No | 0 |
| | 0.95 | 0.20 | 269.0 (199.6–338.8) | Yes | −206.2 (−273.7 to −140.2) |
| | | 0.26 | 192.1 (142.6–242.0) | Yes | −129.3 (−177.8 to −81.8) |
| | | 0.30 | 161.4 (119.8–203.3) | Yes | −98.6 (−139.8 to −58.6) |
| | | 0.50 | 89.7 (66.5–112.9) | No | −26.9 (−50.4 to −3.7) |
| | | 0.70 | 62.1 (46.1–78.2) | No | 0.7 (−16.7 to 17.7) |
| | | 0.69 (difference reaches zero) | 62.8 | No | 0 |
| | 0.99 | 0.20 | 233.4 (178.6–288.5) | Yes | −170.6 (−224.0 to −118.3) |
| | | 0.26 | 177.4 (135.8–219.3) | Yes | −114.6 (−155.8 to −74.6) |
| | | 0.30 | 152.9 (117.0–189.0) | Yes | −90.1 (−125.7 to −55.5) |
| | | 0.50 | 90.5 (69.3–111.9) | No | −27.7 (−49.6 to −6.3) |
| | | 0.70 | 64.3 (49.2–79.4) | No | −1.5 (−18.3 to 14.8) |
| | | 0.72 (difference reaches zero) | 62.8 | No | 0 |

| Age group | Clinician specificity | Clinician sensitivity for malaria/anaemia | Implied true malaria/anaemia share, % (95% CI) | Implied share outside 0-100% | Difference (respondent-reported minus implied), pp (95% CI) |
| --- | ---: | ---: | ---: | --- | ---: |
| 5 years and older | 0.85 | 0.20 | −86.5 (−172.8 to 7.7) | Yes | 137.6 (45.7–221.9) |
| | | 0.26 | −39.3 (−78.6 to 3.5) | Yes | 90.4 (49.2–128.3) |
| | | 0.30 | −28.8 (−57.6 to 2.6) | Yes | 80.0 (50.0–107.6) |
| | | 0.50 | −12.4 (−24.7 to 1.1) | Yes | 63.5 (50.1–76.3) |
| | | 0.70 | −7.9 (−15.7 to 0.7) | Yes | 59.0 (49.2–68.5) |
| | | None (clinician-coded share at or below 1 minus specificity) | Not applicable | Not applicable | Not applicable |
| | 0.90 | 0.20 | 6.7 (−36.4 to 53.8) | No | 44.4 (−1.1 to 86.2) |
| | | 0.26 | 4.2 (−22.8 to 33.7) | No | 46.9 (18.7–72.9) |
| | | 0.30 | 3.4 (−18.2 to 26.9) | No | 47.8 (25.1–68.7) |
| | | 0.50 | 1.7 (−9.1 to 13.5) | No | 49.4 (37.5–61.0) |
| | | 0.70 | 1.1 (−6.1 to 9.0) | No | 50.0 (40.7–59.1) |
| | | 0.11 (difference reaches zero) | 51.1 | No | 0 |
| | 0.95 | 0.20 | 37.8 (9.1–69.2) | No | 13.3 (−16.7 to 41.0) |
| | | 0.26 | 27.0 (6.5–49.5) | No | 24.1 (2.6–44.1) |
| | | 0.30 | 22.7 (5.4–41.5) | No | 28.4 (10.2–45.4) |
| | | 0.50 | 12.6 (3.0–23.1) | No | 38.5 (27.5–49.2) |
| | | 0.70 | 8.7 (2.1–16.0) | No | 42.4 (33.5–51.2) |
| | | 0.16 (difference reaches zero) | 51.1 | No | 0 |
| | 0.99 | 0.20 | 50.9 (28.2–75.7) | No | 0.2 (−23.6 to 22.2) |
| | | 0.26 | 38.7 (21.4–57.5) | No | 12.4 (−5.8 to 29.4) |
| | | 0.30 | 33.4 (18.5–49.6) | No | 17.8 (2.0–32.7) |
| | | 0.50 | 19.7 (10.9–29.4) | No | 31.4 (21.0–41.5) |
| | | 0.70 | 14.0 (7.8–20.8) | No | 37.1 (28.5–45.7) |
| | | 0.20 (difference reaches zero) | 51.1 | No | 0 |

a, the combined malaria/anaemia response against clinician-coded malaria or anaemia (primary) and against clinician-coded malaria alone, which assumes that every combined response meant malaria. b, implied true proportion of malaria or anaemia deaths, (p minus (1 minus specificity)) divided by (sensitivity plus specificity minus 1), where p is the clinician-coded proportion, and the respondent-reported proportion minus it, by age; implied proportions outside 0-100% are not truncated. The last row of each specificity block gives the clinician sensitivity at which the difference reaches zero; none exists at 5 years and older with specificity 0.85, because the clinician-coded proportion is below the false-positive rate. Sensitivity 0.26 with specificity 0.85 are the values estimated in western Kenya (Supplementary Methods). pp, percentage points; CI, confidence interval; 95% CIs are household-clustered percentile bootstrap intervals (10,000 resamples).

**Supplementary Table S10. Respondent-reported, InterVA-5, and InSilicoVA causes against clinician coding on the 11 survey categories, by age, 262 deaths.**

| Metric | Age group | Respondent-reported cause | InterVA-5 | InSilicoVA |
| --- | --- | --- | --- | --- |
| Individual agreement, % (95% CI) | All ages (n=262) | 35.1 (29.4–41.0) | 55.0 (49.1–60.8) | 55.0 (49.1–60.8) |
| | Under 5 years (n=84) | 47.6 (36.8–58.3) | 46.4 (35.3–57.5) | 47.6 (36.6–58.3) |
| | 5 years and older (n=178) | 29.2 (22.9–35.8) | 59.0 (52.0–65.9) | 58.4 (51.2–65.2) |
| Cohen’s kappa (95% CI) | All ages (n=262) | 0.20 (0.14–0.27) | 0.41 (0.33–0.48) | 0.40 (0.33–0.47) |
| | Under 5 years (n=84) | 0.19 (0.05–0.33) | 0.35 (0.25–0.46) | 0.36 (0.25–0.47) |
| | 5 years and older (n=178) | 0.16 (0.10–0.23) | 0.37 (0.27–0.47) | 0.35 (0.24–0.45) |
| Both coded Other (counted as agreement), % (95% CI) | All ages (n=262) | 6.9 (3.9–10.1) | 30.2 (24.7–35.7) | 29.8 (24.3–35.4) |
| | Under 5 years (n=84) | 0.0 (0.0–0.0) | 6.0 (1.2–11.4) | 4.8 (1.2–9.6) |
| | 5 years and older (n=178) | 10.1 (5.8–14.8) | 41.6 (34.6–48.6) | 41.6 (34.5–48.4) |
| Agreement where the clinician-coded cause has a specific category, % (95% CI) | All ages (n=148) | 50.0 (42.0–58.1) | 42.6 (34.5–50.7) | 44.6 (36.6–52.7) |
| | Under 5 years (n=71) | 56.3 (44.9–68.0) | 47.9 (35.7–60.3) | 50.7 (38.8–62.7) |
| | 5 years and older (n=77) | 44.2 (33.8–55.8) | 37.7 (27.3–49.4) | 39.0 (28.6–50.6) |
| CSMF accuracy (95% CI) | All ages (n=262) | 0.59 (0.52–0.65) | 0.76 (0.69–0.81) | 0.73 (0.66–0.78) |
| | Under 5 years (n=84) | 0.73 (0.60–0.83) | 0.56 (0.44–0.66) | 0.57 (0.46–0.68) |
| | 5 years and older (n=178) | 0.51 (0.43–0.58) | 0.81 (0.73–0.88) | 0.79 (0.71–0.84) |

Algorithm cohort: paired deaths with a top cause from both algorithms. Deaths placed in Other by both sources count as agreement. The specific-category subset excludes deaths whose clinician-coded cause was Other or Does not know. CSMF, cause-specific mortality fraction; CI, confidence interval; 95% CIs are household-clustered percentile bootstrap intervals (10,000 resamples).

**Supplementary Table S11. CSMF accuracy of InterVA-5 and InSilicoVA on the extended list without Oedema, with chance-corrected values, by age.**

| Metric | Age group | InterVA-5 | InSilicoVA |
| --- | --- | --- | --- |
| CSMF accuracy (95% CI) | All ages (n=262) | 0.74 (0.67–0.79) | 0.70 (0.63–0.75) |
| | Under 5 years (n=84) | 0.56 (0.43–0.65) | 0.56 (0.44–0.67) |
| | 5 years and older (n=178) | 0.81 (0.72–0.86) | 0.75 (0.66–0.81) |
| Random-allocation benchmark (95% CI) | All ages (n=262) | 0.62 (0.57–0.66) | 0.62 (0.57–0.66) |
| | Under 5 years (n=84) | 0.40 (0.31–0.47) | 0.40 (0.31–0.47) |
| | 5 years and older (n=178) | 0.62 (0.56–0.66) | 0.62 (0.56–0.66) |
| Chance-corrected CSMF accuracy (95% CI) | All ages (n=262) | 0.32 (0.11–0.47) | 0.20 (0.00–0.38) |
| | Under 5 years (n=84) | 0.27 (0.03–0.43) | 0.27 (0.06–0.46) |
| | 5 years and older (n=178) | 0.49 (0.24–0.66) | 0.34 (0.11–0.53) |

CSMF accuracy compares each algorithm’s distribution with the clinician-coded distribution on a scale from 0 to 1. The random-allocation benchmark b is the expected CSMF accuracy of allocating the same deaths at random to the 12 categories (Supplementary Methods); chance-corrected CSMF accuracy is (CSMF accuracy minus b) divided by (1 minus b). CSMF, cause-specific mortality fraction; CI, confidence interval; 95% CIs are household-clustered percentile bootstrap intervals (10,000 resamples).

**Supplementary Table S12. Agreement between respondent-reported and clinician-coded causes on the 11 survey categories, by sex and age.**

| Age group | Sex | Paired deaths, n | Same category, n | Individual agreement, % (95% CI) | Cohen’s kappa (95% CI) | Both coded Other, % (95% CI) |
| --- | --- | --- | --- | --- | --- | --- |
| All ages | Female | 91 | 34 | 37.4 (27.0–47.8) | 0.24 (0.13–0.35) | 6.6 (2.2–12.1) |
| | Male | 173 | 59 | 34.1 (27.3–41.2) | 0.18 (0.10–0.25) | 6.9 (3.4–10.9) |
| Under 5 years | Female | 36 | 17 | 47.2 (29.4–64.1) | 0.26 (0.04–0.46) | 0.0 (0.0–0.0) |
| | Male | 50 | 24 | 48.0 (34.7–61.5) | 0.14 (−0.03 to 0.31) | 0.0 (0.0–0.0) |
| 5 years and older | Female | 55 | 17 | 30.9 (18.5–43.6) | 0.18 (0.06–0.31) | 10.9 (3.6–20.0) |
| | Male | 123 | 35 | 28.5 (21.0–36.3) | 0.15 (0.08–0.23) | 9.8 (4.8–15.4) |

Reported following the SAGER guidelines. Deaths placed in Other by both sources count as agreement. CI, confidence interval; 95% CIs are household-clustered percentile bootstrap intervals (10,000 resamples).

**Supplementary Table S13. Deaths within the eligibility window by window definition (a), and death-to-VA interval (b).**

***a***

| Cohort | Window end | Deaths, n | Date of death missing, n | Before 1 January 2021, n | After window end, n | Within window, n |
| --- | ---: | ---: | ---: | ---: | ---: | ---: |
| Reported deaths (baseline date of death) | Household’s baseline interview date (primary) | 438 | 0 | 0 | 0 | 438 |
| | 31 March 2022 | 438 | 0 | 0 | 10 | 428 |
| | 15 March 2022 (protocol) | 438 | 0 | 0 | 20 | 418 |
| Validated deaths (baseline date of death) | Household’s baseline interview date (primary) | 293 | 0 | 0 | 0 | 293 |
| | 31 March 2022 | 293 | 0 | 0 | 9 | 284 |
| | 15 March 2022 (protocol) | 293 | 0 | 0 | 14 | 279 |
| Analytic cohort (VA date of death) | Household’s baseline interview date (primary) | 272 | 0 | 0 | 1 | 271 |
| | 31 March 2022 | 272 | 0 | 0 | 8 | 264 |
| | 15 March 2022 (protocol) | 272 | 0 | 0 | 9 | 263 |
| Paired cohort (VA date of death) | Household’s baseline interview date (primary) | 264 | 0 | 0 | 1 | 263 |
| | 31 March 2022 | 264 | 0 | 0 | 8 | 256 |
| | 15 March 2022 (protocol) | 264 | 0 | 0 | 9 | 255 |

***b***

| Cohort | Records, n | Death-to-VA interval, median months (IQR) | Range, months | Interview date from Id10012, n | Interview date from form start, n | Interview date from submission time, n |
| --- | --- | --- | --- | --- | --- | --- |
| Analytic cohort | 272 | 15.3 (11.7–18.7) | 6.4–22.5 | 44 | 228 | 0 |
| Paired cohort | 264 | 15.1 (11.6–18.5) | 6.4–22.5 | 44 | 220 | 0 |

a, reported and validated deaths use the baseline date of death, and the analytic and paired cohorts the VA date of death; the primary window runs from 1 January 2021 to the household’s baseline interview date. b, interval from the VA date of death to the interview date, which was the date recorded on the VA form (Id10012) or otherwise the date the form was opened. IQR, interquartile range; VA, verbal autopsy.
